# Predicting Hospital Length of Stay After ICU Admission for Sepsis: A Discrete-Time Competing-Risks Model

**DOI:** 10.64898/2026.12.01.26368844

**Authors:** Ahad Khaleghi Ardabili, Anthony S Bonavia

## Abstract

**Background:** Accurate forecasting of ICU discharge timing is critical for capacity planning, yet conventional binary or multinomial performance metrics ignore the natural ordering of departure days and can mi-represent clinically relevant errors. Recent systematic reviews have highlighted the promise, and the methodological challenges, of AI-based length-of-stay (LoS) prediction tools. Proper scoring rules that respect category order, such as the ranked probability score (RPS), are needed to evaluate probabilistic forecasts.

**Objective:** To develop a probabilistic multi-day ICU discharge model using tree-based machine learning and to assess its discrimination, calibration, and transportability with strictly proper scoring rules.

**Methods:** We used adult ICU admissions from the MIMIC-IV database for development (n≈58 000) and the eICU Collaborative Research Database for external validation (n≈32 000). Demographics, admission diagnoses, vital signs, laboratory values, and treatment variables collected in the first 24 h were extracted; comorbidities were defined using ICD-9/10 coding algorithms. Gradient-boosted decision trees (XGBoost) were trained with minimal hyper-parameter tuning, exploiting their robustness to uninformative features and irregular relationships. Missing values were handled natively during tree construction. The model output a probability distribution across ordered discharge-day categories. Primary performance was measured with the RPS; secondary metrics included log-loss, Brier score, calibration slope/intercept, and the Integrated Calibration Index (ICI) within a calibration hierarchy framework.

**Results:** In internal validation the model achieved an RPS of 0.13 (95 % CI 0.12 - 0.14), compared with 0.22 for a baseline multinomial logistic regression, and log-loss/Brier scores of 0.58/0.19 respectively. External validation yielded an RPS of 0.15 (95 % CI 0.14 - 0.16); calibration slope after simple recalibration was 1.02 (intercept -0.03) and ICI indicated good overall agreement. Performance declined modestly when the model was transported without refitting (ΔRPS ≤ 0.02), but local recalibration restored distributional accuracy, consistent with prior observations that transportability often requires site-specific calibration. Discrimination for prolonged stay (≥14 days) was lower in eICU-CRD than in MIMIC-IV, whereas discrimination for in-hospital death remained strong, reflecting differences in case-mix and outcome prevalence across settings.

**Conclusions:** Gradient-boosted trees provide accurate, well-calibrated probabilistic forecasts of ICU discharge while naturally handling missing EHR data. Employing the RPS ensures that evaluation aligns with the ordered nature of discharge outcomes, and external validation demonstrates satisfactory model transportability across heterogeneous hospital settings. This framework can support real-time capacity planning and improve resource allocation in critical care environments.

## Introduction

Sepsis is a life-threatening condition resulting from a dysregulated immune response to infection [1], affecting over 48 million people worldwide and accounting for 11 million deaths annually [2]. Septic shock carries a mortality risk of approximately 40% and often requires immediate intensive care unit (ICU) admission for close monitoring and treatment. Patients with sepsis may therefore occupy hospital beds for prolonged and highly variable periods. Traditional scoring systems (e.g., SIRS, SOFA) and recent deep learning models, including recurrent neural networks and transformers [3–5], have primarily focused on early detection and binary risk-stratification. In contrast, forecasting when an individual patient is likely to leave the hospital can help patients and their support networks plan for the transition of care, while enabling hospitals to predict bed availability days in advance. Developing an operational length of stay (LoS) forecasting method raises several methodological challenges, including outcome representation, competing risks, model architecture for tabular data, and probabilistic evaluation.

The mathematical representation of LoS determines the clinical and operational utility of a forecast. LoS is a non-negative, strongly right-skewed, and heavy-tailed continuous outcome, which makes ordinary linear regression unsuitable [6]. Count models, such as negative binomial regression or Poisson, and regression on a log-transformed outcome are also used. However, when residuals are heteroscedastic, simply back-transforming predictions from the log scale can systematically underestimate the mean. Smearing corrections may be needed to obtain less biased estimates for bed-planning purposes [7,8]. Another common approach is to dichotomize LoS into categories such as “prolonged” and “normal” stay. This discards temporal detail, reduces statistical power, and precludes estimating the number of beds expected to remain occupied on future days [9]. Modeling the distribution of departure across a multi-day horizon instead preserves temporal information and can provide both expected daily departures and the cumulative probability of prolonged hospitalization.

Forecasting hospital departure also requires accounting for death as an alternative outcome to discharge alive. In conventional survival analysis, in-hospital death may be treated as a right-censored observation. This approach assumes that patients who die would, if they had survived, have the same subsequent discharge pattern as patients who remained hospitalized. Since non-informative censoring is generally an unrealistic assumption in this setting, it may lead to an overestimate of the cumulative probability of discharge [10]. Discrete-time competing-risks models address this by jointly representing alternative outcomes [11], estimating separate daily probabilities of live discharge and in-hospital death among patients who remain at risk [12].

Selecting a machine learning architecture involves matching the model’s inductive bias to the structure of the clinical data. First-day ICU records typically comprise tabular electronic health record (EHR) data, with a fixed set of heterogeneous variables, skewed distributions, and clinically meaningful thresholds. Benchmarks across tabular datasets have found that tree-based ensembles, including gradient-boosted trees [13] such as LightGBM, often outperform deep learning architectures while requiring less hyperparameter tuning [14,15]. This advantage is consistent with the ability of decision trees to accommodate uninformative features and irregular, non-smooth relationships between physiological predictors and outcomes. EHR data also exhibit informative missingness: clinicians’ decisions about whether and when to collect a measurement may themselves carry prognostic information [16]. Mean imputation and forward or backward filling can obscure this signal. Gradient-boosted trees can account for missing values during tree construction, directing them to the most predictive branch without requiring a separate imputation step [17].

Probabilistic forecasts are better suited than rigid binary decisions to the uncertainty inherent in capacity planning. Predicting departure over a multi-day horizon yields a probability distribution across ordered temporal categories. Evaluation therefore calls for strictly proper scoring rules that reward accurate probabilities and penalize errors appropriately [18]. Standard multiclass metrics, such as log loss and the Brier score, do not explicitly account for category order; consequently, they may penalize predictions one day from the observed departure similarly to predictions that are much farther away. The ranked probability score (RPS) addresses this limitation by comparing cumulative predicted and observed distributions, with larger penalties for probability assigned farther from the true departure day [19,20]. LoS forecasts are also sensitive to differences among institutions and local discharge practices [21], so performance may decline under external validation. Evaluation using large, multicenter databases can help distinguish limitations in model transportability from differences in case-mix [22] and inform local recalibration for new settings [23].

## Methods

### Data sources

The model was developed using the Medical Information Mart for Intensive Care IV (MIMIC-IV, version 3.1, last accessed Nov 3 2026) [24], a deidentified database of patients admitted to the intensive care units of the Beth Israel Deaconess Medical Center, Boston, Massachusetts. External validation used the eICU Collaborative Research Database (eICU-CRD, version 2.0, last accessed Oct 1 2026) [25], which contains ICU admissions to 208 hospitals across the United States in 2014 and 2015. Both databases are available through PhysioNet [26].

### Study population

The study was designed following STROBE guidelines. Inclusion criteria were adult patients with sepsis [27] and who were admitted to the ICU within 24h of sepsis onset. Since a patient may be admitted to the ICU more than once during an index hospitalization, we retained only the first ICU stay. Exclusion criteria were (1) elective or same-day surgical admissions with an operating-room transfer, and (2) patients who died <24h following ICU admission. The final development cohort is shown in Figure 1. No formal sample size calculation was performed; all eligible stays in both databases were used.

**Figure 1.**
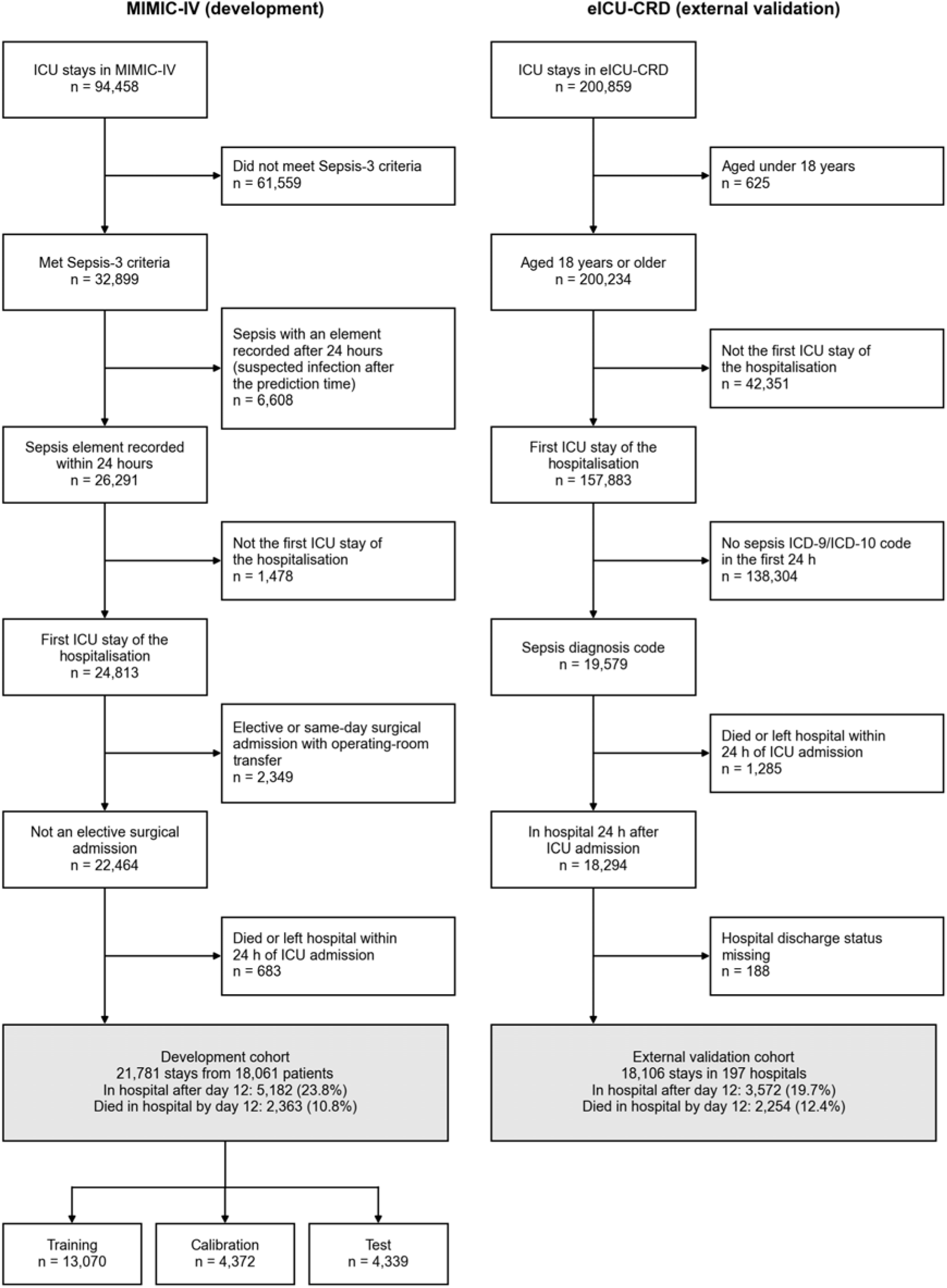
Selection of the development (MIMIC-IV) and external validation (eICU-CRD) cohorts. Exclusions were applied in the order shown. The MIMIC-IV cohort was split at the patient level into training, calibration and test sets. Outcome counts refer to the 14 days (two weeks) after the prediction time (24 hours after ICU admission).

### Prediction time, observation window, and outcome

The prediction model utilized data collected between 6 hours before to 24 hours after ICU admission, consistent with established ‘first-day’ definitions in the MIMIC database [24]. The 6-hour look-back represents pre-ICU admission resuscitation conducted in the emergency department.

The primary outcome was the day on which the patient left hospital, counted from the prediction time. Day d (d = 1, …, 14) was defined as the interval from 24 × (d − 1) to 24 × d hours after the prediction time. Patients alive and still in hospital after day 14 formed a final binary category of ‘prolonged’ hospital LoS. In-hospital death and hospital discharge alive were treated as competing events; while both free a hospital bed, they represent opposing clinical cohorts. In MIMIC-IV, hospital discharge time was used as the event time for both events; for patients who died in hospital, the recorded discharge time corresponded to the time of death. In eICU-CRD, the event time was derived from the hospital discharge offset and the event type from the hospital discharge status. The outcome was derived from administrative records, without reference to the predictors.

### Variables

Variables were limited to those that (1) could be derived within the observation window, and (2) were available and defined equivalently in both databases. They comprised vital signs, selected laboratory tests and blood gases, the lowest Glasgow Coma Scale score, invasive/non-invasive ventilation, use of supplemental oxygen therapy, administration of blood products, use of inotropes/vasopressors (dopamine, epinephrine, norepinephrine, phenylephrine and vasopressin), use of dialysis, total fluid intake and output, enteral and parenteral nutrition, selected bedside procedures, and demographic and administrative variables (age, sex, admission weight, race, the hour of ICU admission and the time from hospital to ICU admission). These variables are summarized in Supplementary Table S4.

Variables excluded because they did not meet both inclusion criteria above were blood gas measurements, troponin assays, measurement counts, code-status documentation, prior hospitalizations, and insurance information. Race was coded as white versus non-white. Since eICU-CRD recorded “other” and “unknown” as one category, “other” was treated as missing in both databases.

### Preprocessing

Values were converted to common units. Physiologically implausible values were set to missing, according to prespecified ranges (Supplementary Methods); no stays were excluded on this basis. We then excluded variables with more than 85% missingness or zero variance and removed one variable from each pair of predictors with a Spearman correlation greater than 0.95, retaining the variable with fewer missing values. These criteria were prespecified and did not depend on the outcome. The final model included 120 predictors plus a day index. All preprocessing rules and thresholds established using the training set were applied unchanged to the MIMIC-IV test set and eICU-CRD.

### Model development

The MIMIC-IV cohort was split at the patient level into a training set (60% of stays), a calibration set (20%) and a test set (20%), so that no patient contributed to more than one set. We formulated prediction as a discrete-time competing-risks problem [12]. Each hospital stay was represented by one record for each day at risk, up to 14 days after the 24-hour ICU prediction landmark. We trained a gradient-boosted decision tree model (LightGBM [15]) as a multiclass classifier. For each day, the model predicted whether a patient who remained in hospital at the start of the day would remain hospitalized (h₀,d), be discharged alive (h₁,d), or die during the day (h₂,d); day was included as a predictor.

The marginal probabilities of discharge alive and in-hospital death on day d were obtained by multiplying the corresponding conditional probability by the probability of remaining hospitalized through all preceding days:

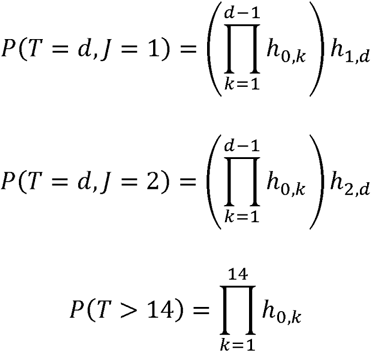

Here, T represents the day of hospital departure and J represents the type of departure (1 for discharge alive and 2 for in-hospital death). For day 1, the product over preceding days is defined as one.

We combined the daily conditional probabilities to estimate, for each patient, the probability of live discharge and of in-hospital death on each of days 1-14, as well as the probability of remaining in hospital beyond day 14. Hyperparameters were prespecified and were not tuned (learning rate 0.03, 400 trees, maximum depth 5, 31 leaves).

We recalibrated the predicted daily probabilities using multinomial logistic regression fitted on the MIMIC-IV calibration set. The model included the predicted log-odds of live discharge and in-hospital death, each relative to continued hospitalization, a natural cubic spline of prediction day with four degrees of freedom, and interactions between each log-odds term and the spline. This specification constrained the three calibrated probabilities to sum to one while allowing calibration to vary smoothly across the 14-day prediction horizon. We then applied the fitted calibrator to the held-out MIMIC-IV test set without further updating.

We also assessed whether recalibration improved predictions when the model was applied to eICU-CRD. We divided the 197 hospitals included in eICU-CRD into two non-overlapping groups: group A (98 hospitals) and group B (99 hospitals), stratified by geographic region and hospital bed-size category where feasible. We fitted the recalibration model using outcomes from group A hospitals and evaluated it in group B (A→B), then reversed the roles of the groups (B→A).

We evaluated two levels of recalibration. In level I, we updated only the intercepts and the day-dependent terms, retaining the original calibration relationship as a fixed offset. In level II, we refitted the entire multinomial logistic calibrator using data from the fitting hospitals.

### Model output

For each patient, the model estimates the probability of hospital departure on each day through day 14, separately for live discharge and in-hospital death. These daily probabilities can be used to derive cumulative probabilities, such as the probability of live discharge within 3 days, and the probability of remaining in hospital beyond 14 days. No classification threshold was applied.

### External validation

We applied the same model to eICU-CRD, without refitting, to quantify transportability. eICU-CRD data was processed using the same rules established with the MIMIC-IV training set, including plausibility ranges and category mappings. Measurement units were converted where necessary, and variables recorded differently across the two databases were harmonized when possible. Nothing was fitted on eICU-CRD for the transported evaluation.

### Performance evaluation

To evaluate the predicted distribution of hospital-departure times, we calculated the ranked probability skill score (RPSS), based on the ranked probability score (RPS). The prediction horizon formed 15 ordered categories: hospital departure (alive or in-hospital death), on days 1-14 and continued hospitalization beyond day 14. The RPS evaluates agreement between predicted and observed cumulative departure distributions, with greater penalties for predictions concentrated farther from the observed departure day [11,19,20]. For each patient,

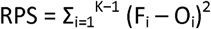

where K = 15 is the number of outcome categories, F_i_ is the predicted cumulative probability of discharge alive or death by category i, and O_i_ is 1 if the patient had left hospital by then and 0 otherwise; RPS was averaged over patients. To assess improvement over a reference forecast, we calculated the RPSS as

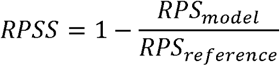

where the reference forecast was based on the observed distribution of hospital-departure days in the specified reference population. An RPSS greater than zero indicates better predictive performance than the reference forecast, a value of zero indicates equal performance, and a negative value indicates worse performance.

For the primary evaluation, the reference was simply the overall distribution observed in the MIMIC-IV training set. On the other hand, because the observed distribution of departure days varies significantly across the different hospitals in eICU-CRD, we additionally evaluated the model performance against a hospital-level reference. This local reference was derived from the historical distribution of the specific hospitals used for fitting and essentially represents the baseline naive forecast that an institution could make if they were relying solely on their own historical data without any personalized patient-level predictions.

Discrimination for a prolonged stay (remaining in hospital after day 14) was measured with the area under the receiver operating characteristic curve (AUROC) and the area under the precision-recall curve (PR-AUC), and summarized as lift, the PR-AUC minus the prevalence.

Discrimination for in-hospital death by day 14 was measured with the AUROC.

Calibration was assessed for the cumulative probability of leaving hospital (alive or dead) by each day from 1-14 [28], using calibration-in-the-large (the intercept with the slope fixed at 1), the calibration slope, the ratio of observed to expected events (O/E). An O/E ratio of 1 indicated agreement between observed and predicted cumulative departure probabilities, and a calibration slope of 1 indicated ideal prediction dispersion.

Calibration was further evaluated using the integrated calibration index (ICI) [29] estimated with locally weighted regression without robustness iterations, and a decile-based expected calibration error, together with calibration plots. Both metrics summarize discrepancies between predicted and observed probabilities, with lower values indicating better calibration. Calibration plots were also examined.

Ninety-five percent confidence intervals were estimated using 1,000 clustered bootstrap replicates, resampling patients in MIMIC-IV and hospitals in eICU-CRD to account for within-cluster dependence.

### Analyses of transportability

To examine variation in performance within eICU-CRD, we first trained the model directly in that database using five-fold cross-validation grouped by hospital. This estimated the performance achievable in eICU-CRD using the same predictors. We repeated this with folds grouped by patient, both with and without hospital identity as a predictor, to assess the contribution of hospital identity to outcome prediction.

We also estimated AUROC for prolonged stay separately for each hospital with at least 10 prolonged stays and 10 non-prolonged stays. We pooled hospital-specific estimates using random-effects meta-analysis, reported a 95% prediction interval, and compared the pooled estimate with the overall AUROC. These models trained in eICU-CRD were used only for diagnostic analyses.

### Software, reproducibility and data availability

Analyses were performed in Python 3.12.8 with LightGBM 4.6.0, scikit-learn 1.6.1, statsmodels 0.14.6, SciPy 1.17.1, NumPy 2.4.4 and pandas 2.3.3. Random seeds were fixed and models were trained in deterministic mode, so that rerunning the code reproduces the reported results exactly. Clinical data are available from PhysioNet to credentialed users.

## Results

### Participants

The development and validation cohorts are shown in the flow diagram (Figure 1), per STROBE guidelines.

Both cohorts had similar median ages (68 and 67 years for MIMIC-IV and eICU-CRD, respectively). Overall in-hospital mortality was 14.1% (3,074/21,781) in the MIMIC-IV cohort and 14.9% (2,704/18,106) in the eICU-CRD cohort (Supplementary Tables S1 and S8). Within the 14-day prediction horizon, in-hospital mortality was 11.6% (2,517/21,781) and 13.0% (2,348/18,106), respectively. In the held-out MIMIC-IV test cohort, mortality by day 14 was 11.4% (490/4,317).

There were more women in eICU-CRD (48.6% vs. 42.9%) and less patients undergoing invasive mechanical ventilation (32.3% vs. 45.8%) (Supplementary Table S8). The median hospital LoS was also shorter in eICU-CRD (7.2 vs. 8.0 days; Supplementary Table S1).

When comparing the MIMIC-IV held-out set with the eICU-CRD cohort, hospital discharge by day 3 was more common in eICU-CRD (25.5% vs. 18.5%), as was discharge after day 14 (14.8% vs. 19.2%) (Supplementary Table S1). Detailed predictor summaries are provided in Supplementary Table S8.

### Model development and specification

We ranked the contribution of each predictor using SHAP (Shapley additive explanation) values, summarized as the mean absolute SHAP value averaged over 14 days (Figure 2). The five predictors with the largest mean absolute SHAP values for remaining in-hospital were admission weight, supplemental oxygen therapy, age, lowest blood ionized calcium concentration, and highest blood chloride concentration (Figure 2A). With respect to discharge alive, lowest Glasgow Coma Scale score, urine output, norepinephrine, lowest blood albumin concentration, and supplemental oxygen therapy were most predictive of the outcome (Figure 2B). With respect to in-hospital death, the patient’s age, lowest Glasgow Coma Scale score, urine output rate, lowest blood lactate concentration, and total fluid output were most predictive of the outcome. (Figure 2C)

**Figure 2.**
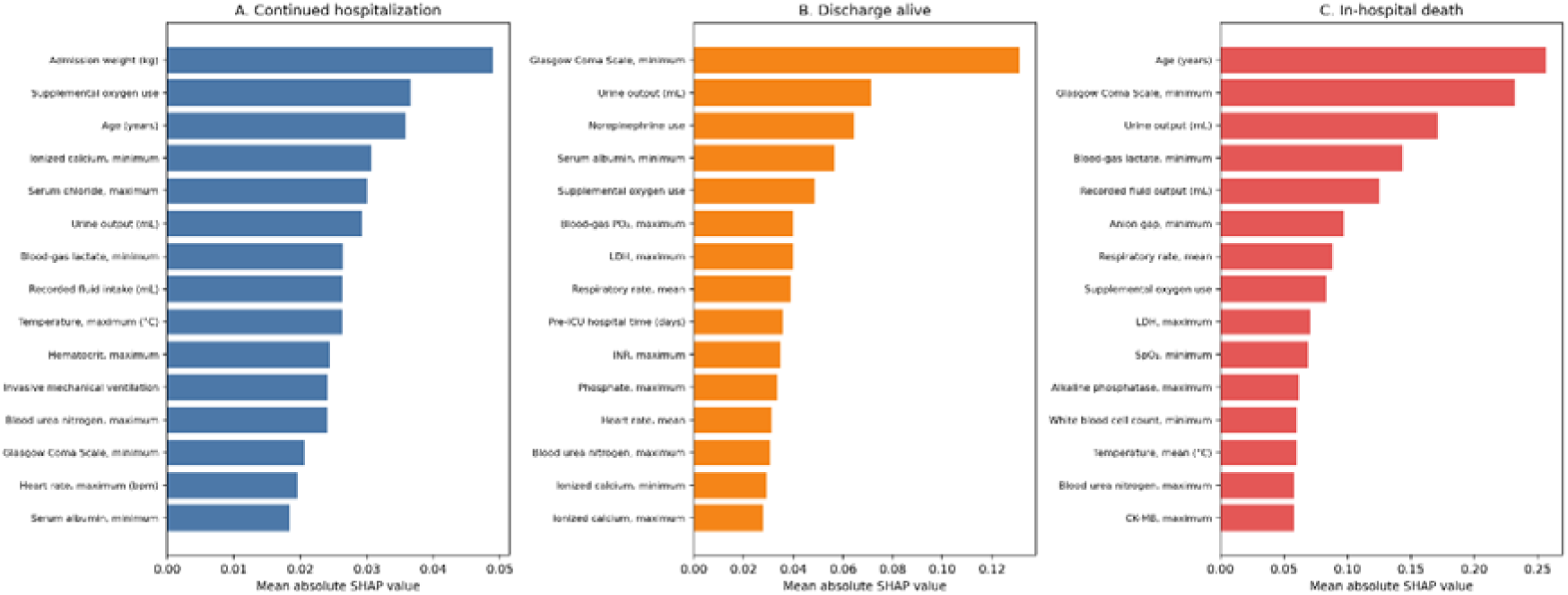
Mean absolute SHAP (Shapley additive explanation) value of the 15 most influential predictors for (A) length of hospital stay, (B) discharge alive, and (C) in-hospital death. Values were computed in the MIMIC-IV training set for each day of the 14-day horizon.

Use of supplemental oxygen therapy was among the top ten predictors for mean absolute SHAP values for every outcome. Urine output ranked sixth highest for hospital LoS, second highest for discharge alive, and third highest for in-hospital death. The lowest Glasgow Coma Scale score was the largest contributor to discharge alive and the second largest contributor to in-hospital death, after age.

### Internal validation using MIMIC-IV test set

The model predicted a hospital LoS >14 days with an AUROC of 0.756 (95% CI, 0.738 - 0.775) and a lift of 0.222 (95% CI, 0.193 - 0.254), and in-hospital death by day 14 with an AUROC of 0.848 (0.830 - 0.866) (Table 1). The RPSS for the predicted distribution of hospital departure days was 0.151 relative to the MIMIC-IV training set distribution. For the cumulative probability of leaving the hospital by days 1,3,7, and 14, the observed-to-expected ratios were 0.945, 0.944, 0.993 and 0.997, respectively; the corresponding calibration slopes were 0.957, 1.074, 0.912 and 1.038.

**Table 1.**
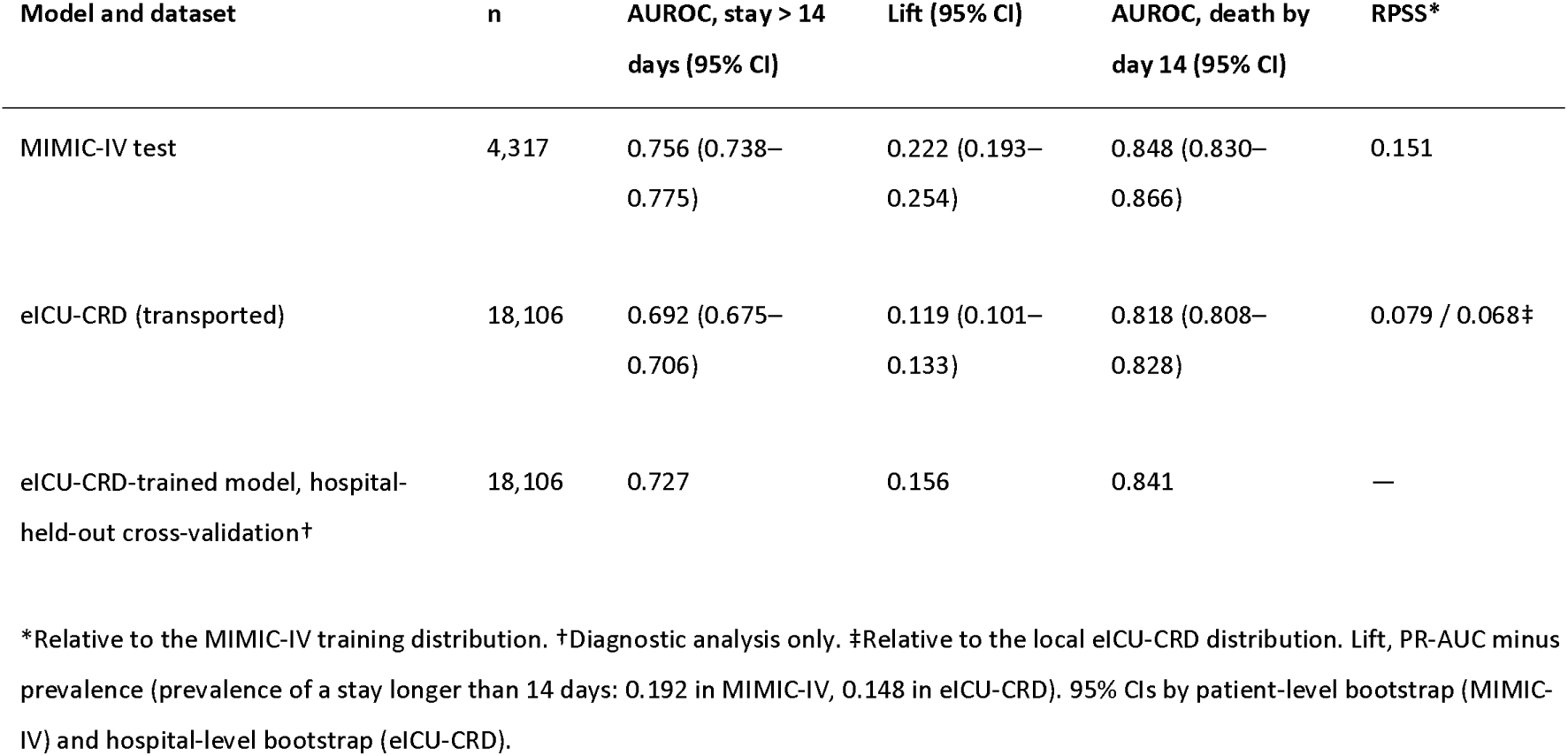
Model performance.

### External validation using eICU-CRD

Applied to eICU-CRD without refitting, the model predicted a hospital LoS >14 days with an AUROC of 0.692 (95% CI, 0.675 - 0.706) and a lift of 0.119 (95% CI, 0.101 - 0.133). For in-hospital death by day 14, the AUROC was 0.818 (0.808 to 0.828) (Table 1). The RPSS was 0.079 relative to the MIMIC-IV training-set distribution and 0.068 relative to the overall eICU-CRD outcome distribution, indicating better prediction of departure times than the population-level reference forecasts. RPSS values were also positive in both hospital groups when compared with the outcome distribution in the respective fitting group: 0.067 (95% CI, 0.048 to 0.082) and 0.071 (95% CI, 0.051 - 0.089); Table 2).

**Table 2.**
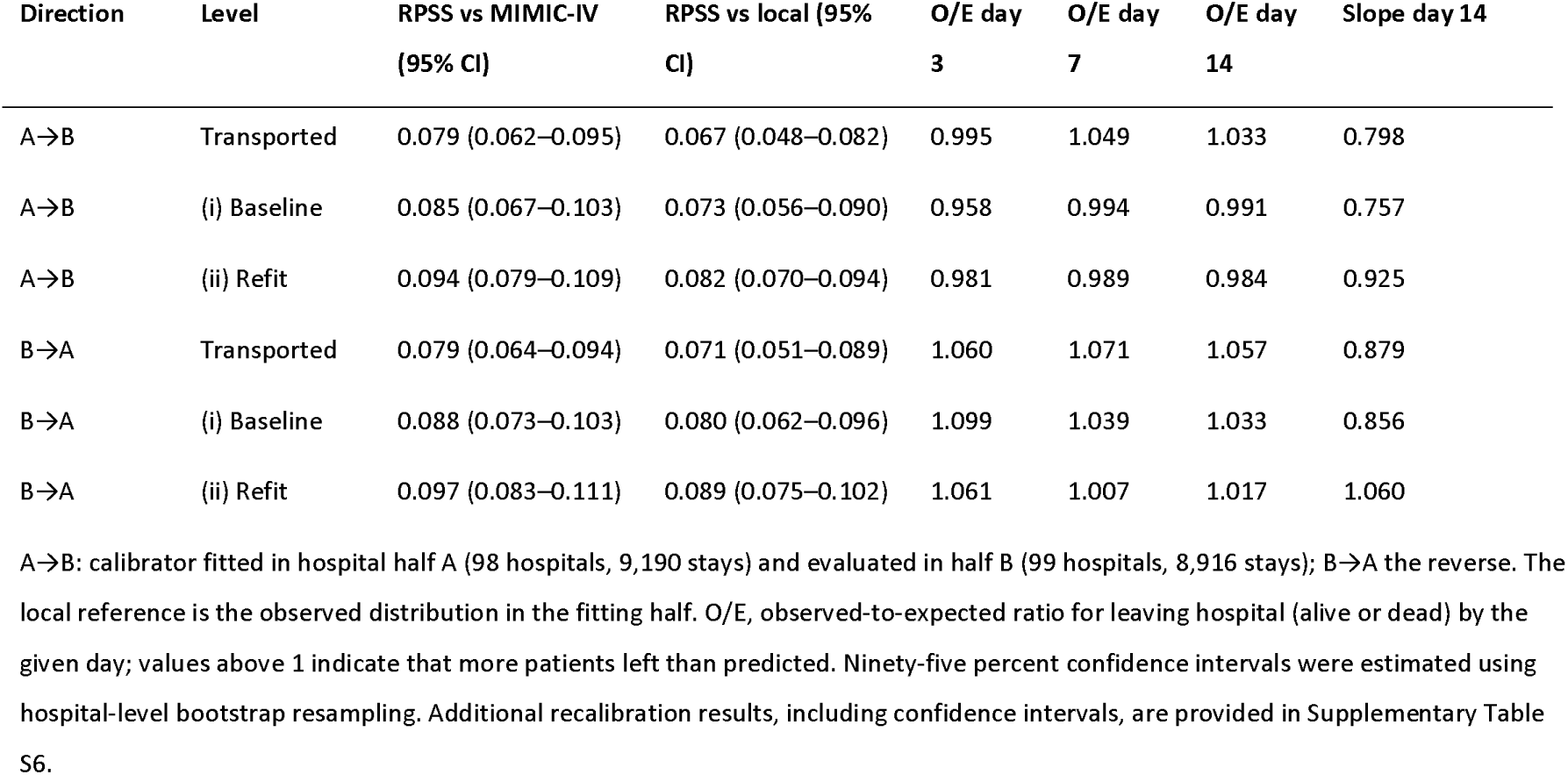
External validation in eICU-CRD before and after local recalibration.

For the transported evaluation, the observed-to-expected ratios for leaving hospital by days 1, 3, 7, and 14 were 0.867, 1.027, 1.060, and 1.045, respectively. The corresponding calibration slopes were 0.851, 0.686, 0.743, and 0.832; all were below 1.

### Recalibration

Local recalibration improved RPSS relative to the local reference forecast. Level I recalibration yielded RPSS values of 0.073 (95% CI, 0.056 to 0.090) for A→B and 0.080 (95% CI, 0.062 to 0.096) for B→A. Refitting the full calibrator (level II) increased these values to 0.082 (95% CI, 0.070 to 0.094) and 0.089 (95% CI, 0.075 to 0.102). After level II recalibration, the day-14 calibration slopes were 0.925 and 1.060, and the corresponding day-14 observed-to-expected ratios were 0.984 and 1.017 (Table 2). Prolonged-stay discrimination changed little: AUROC increased from 0.687 and 0.698 before recalibration to 0.699 and 0.708 after level II recalibration.

### Analyses of transportability

When trained in eICU-CRD and evaluated in held-out hospitals, the model achieved an AUROC was 0.727 and a lift of 0.156. The AUROC difference between the MIMIC-IV model and the transported model was 0.064 (0.756 vs 0.692). Of this difference, 0.029 was also observed between the MIMIC-IV model and the eICU-CRD-trained model (0.756 vs 0.727); the remaining 0.035 was the difference between the eICU-CRD-trained and transported models (0.727 vs 0.692). Adding hospital identity as a predictor did not improve performance under patient-grouped cross-validation: the AUROC was 0.731 with and without hospital identity.

Within-hospital AUROC could be estimated for 78 hospitals, which accounted for 80.4% of stays. For the transported model, the random-effects pooled within-hospital AUROC was 0.679 (95% CI, 0.664 to 0.694, τ² = 0.0015), close to the overall AUROC of 0.692; the 95% prediction interval was 0.601-0.758. For the eICU-CRD-trained model, the corresponding pooled AUROC was 0.722 (95% CI, 0.707 to 0.737, τ² = 0.0019), with a 95% prediction interval of 0.633 - 0.811.

### Sensitivity analyses

Removing fluid-related variables and race had little effect on model output. In the MIMIC-IV test set, the AUROC for LoS > 14 days was 0.750 (95% CI, 0.731 to 0.768) without fluid-related variables and 0.757 (0.740 to 0.776) without race, compared with 0.756 for the model. In eICU-CRD, the corresponding AUROCs were 0.690 (95% CI, 0.673 to 0.703) and 0.693 (95% CI, 0.676 to 0.707), compared with 0.692 (95% CI, 0.675 to 0.706) for the full model. Discrimination for in-hospital death by day 14 was also similar: the eICU-CRD AUROC was 0.818 without fluid-related variables, 0.818 without race, and 0.818 for the full model.

Without fluid-related variables, the transported model’s RPSS was 0.074 relative to the MIMIC-IV training-set and 0.063 relative to the local eICU-CRD distribution, compared with 0.079 and 0.068, respectively, for the full model. After level II recalibration, RPSS values relative to the local reference were also similar across model variants. In the A→B and B→A directions, respectively, values were 0.079 and 0.088 without fluid-related variables, 0.083 and 0.088 without race, and 0.082 and 0.089 for the full model (Supplementary Table).

## Discussion

In this study, we developed a patient-level model to forecast hospital departure after ICU admission for sepsis, representing live discharge and in-hospital death as competing outcomes across a 14-day horizon. In the MIMIC-IV test set, the model discriminated prolonged stays and in-hospital death and produced useful probabilistic forecasts of departure timing relative to a population-level reference. When transported to eICU-CRD without refitting, performance declined, particularly for identifying stays longer than 14 days. However, the model’s departure-time forecasts remained better than both the MIMIC-IV training-set reference and the overall eICU-CRD reference. Local recalibration improved these forecasts, while having little effect on prolonged-stay discrimination.

The results illustrate the value of predicting a distribution of departure times rather than assigning patients to a binary category, an approach that complements prior length-of-stay prediction work, including studies using binary outcomes and competing-risk methods [30–34]. The RPSS assesses both the probability assigned to outcomes and their temporal ordering, and positive scores against the population-level references indicate that the forecasts improved the predictive accuracy beyond the overall distribution of departure days. This output can support questions that a binary prolonged-stay prediction cannot address, such as the probability of live discharge within a specified period. Modeling death as a competing event also distinguishes live discharge from death rather than treating both as equivalent departures or assuming that patients who die would otherwise follow the discharge pattern of survivors [35,36].

Transportability was mixed, consistent with the need to assess predictive performance in settings beyond model development [37, 38]. In eICU-CRD, discrimination for prolonged stay was lower than in the MIMIC-IV test set, while discrimination for in-hospital death remained comparatively strong. The eICU-CRD-trained model’s AUROC for prolonged stay was between the MIMIC-IV and transported-model AUROCs. This pattern suggests that differences in the source population or outcome distribution may account for part of the performance gap, while differences between the transported model and the eICU-CRD-trained model point to an additional loss associated with applying a model developed in MIMIC-IV. These comparisons are diagnostic rather than a formal decomposition of the causes of performance differences. The absence of an improvement from adding hospital identity under patient-grouped cross-validation suggests that hospital identity alone did not provide useful additional discrimination in that analysis. At the same time, the wide prediction interval for hospital-specific AUROCs indicates meaningful variation across hospitals; aggregate performance should therefore not be assumed to describe every site [39].

Calibration was less stable than discrimination after transport. The day-specific observed-to-expected ratios showed some mismatch, and calibration slopes below 1 indicate that predictions were more dispersed than observed outcomes. Local recalibration improved RPSS relative to the fitting hospitals’ outcome distributions in both directions of the hospital split. Refitting the complete calibrator produced further improvements over updating only its baseline and day-dependent terms, and day-14 calibration was closer to ideal after full refitting. These findings support evaluating calibration separately from discrimination and suggest that local data may help adapt forecasts to differences in discharge patterns [37, 38, 40]. Recalibration nevertheless requires outcomes from a set of hospitals or patients in the target setting; its performance in these split-sample analyses does not establish that the same gains would occur with smaller or differently selected calibration samples.

The sensitivity analyses found little change in discrimination when fluid-related variables or race were removed. Removing fluid-related variables modestly lowered RPSS before recalibration, while results after full recalibration were similar across the model variants. These findings suggest that the model’s performance was not dependent on race or on fluid-related variables alone. They do not, however, establish fairness across demographic groups or rule out bias arising from other variables, measurement practices, or differences in access to care. Similarly, the SHAP summaries identify predictors that contributed to model predictions but should be interpreted as descriptions of model behavior, not as estimates of causal effects.

This study has several limitations. The model was developed using retrospective data from a single center and externally evaluated in a multicenter database, but both sources may differ from contemporary clinical settings in patient mix, data collection, and discharge practices [37, 38].

Harmonizing variables across databases may also have reduced the information available to the model or introduced measurement differences. The prediction horizon was limited to 14 days, and performance beyond that point was summarized as continued hospitalization rather than a day-specific forecast. Finally, these analyses evaluate predictive performance, not whether using the forecasts changes bed management, clinical decisions, or patient outcomes. Prospective evaluation is needed to establish whether the forecasts are sufficiently accurate, timely, and actionable for routine use [37, 38].

Overall, the model produced probabilistic forecasts of hospital departure that were informative in both the development and external validation databases. Its performance declined when transported to eICU-CRD, but local recalibration improved distributional predictions across hospital groups. These results support further evaluation of competing-risks forecasts as a way to represent uncertainty in hospital length-of-stay prediction, while emphasizing the need to assess local calibration and clinical utility before deployment.

## Declarations

### Ethics and Consent to Participate

This study used de-identified data from MIMIC-IV and eICU-CRD, accessed through PhysioNet. No additional institutional ethics approval or informed consent was required for this secondary analysis.

### Data availability statement

All data were obtained through PhysioNet and used in accordance with the applicable data use agreements.

## References

1. M. Singer, C.S. Deutschman, C.W. Seymour, M. Shankar-Hari, D. An nane, M. Bauer, R. Bellomo, G.R. Bernard, J.D. Chiche, C.M. Cooper smith, R.S. Hotchkiss, M.M. Levy, J.C. Marshall, G.S. Martin, S.M. Opal, G.D. Rubenfeld, T. vanderPoll, J.L. Vincent, D.C. Angus, the third international consensus definitions for sepsis and septic shock (sepsis-3), JAMA315(8)(2016)801–10. doi:10.1001/jama.2016.0287. URL https://www.ncbi.nlm.nih.gov/pubmed/26903338

2. K.E. Rudd, S.C. Johnson, K.M. Agesa, K.A. Shackelford, D. Tsoi, D.R. Kievlan, D.V. Colombara, K. S. Ikuta, N. Kissoon, S. Finfer, C. Fleischmann-Struzek, F.R. Machado, K.K. Reinhart, K. Rowan, C.W. Seymour, R. S. Watson, T. E. West, F. Marinho, S. I. Hay, R. Lozano, A.D. Lopez, D.C. Angus, C.J.L. Murray, M. Naghavi, Global, regional, and national sepsis incidence and mortality,1990-2017: analysis for the global burden of disease study, Lancet 395(10219)(2020) 200–211. doi:10.1016/S0140-6736(19)32989-7. URL https://www.ncbi.nlm.nih.gov/pubmed/31954465

3. S.P. Shashikumar, C.S. Josef, A. Sharma, S. Nemati, Deep AISE an interpretable and recurrent neural survival model for early prediction of sepsis, Artificial Intelligence in Medicine 113 (2021) 102036. doi:10.1016/j.artmed.2021.102036.

4. Y. Tang, Y. Zhang, J. Li, A time series driven model for early sepsis prediction based on transformer module, BMC Medical Research Methodology 24(1) (2024) 23. doi:10.1186/s12874-023-02138-6.

5. M. Scherpf, F. Gräßer, H. Malberg, S. Zaunseder, Predicting sepsis with a recurrent neural network using the mimic iii database, Computers in Biology and Medicine 113 (2019) 103395. doi:10.1016/j.compbiomed.2019.103395.

6. E.M. Carter, H.W.W. Potts, Predicting length of stay from an electronic patient record system: a primary total knee replacement example, BMC Medical Informatics and Decision Making 14 (2014) 26. doi:10.1186/1472-6947-14-26.

7. W.G. Manning, The logged dependent variable, heteroscedasticity, and the retransformation problem, Journal of Health Economics 17(3) (1998) 283–295. doi:10.1016/s0167-6296(98)00025-3.

8. N. Duan, Smearing estimate: a nonparametric retransformation method, Journal of the American Statistical Association 78(383) (1983) 605–610. doi:10.1080/01621459.1983.10478017.

9. D.G. Altman, P. Royston, The cost of dichotomising continuous variables, BMJ 332(7549) (2006) 1080. doi:10.1136/bmj.332.7549.1080.

10. H. Putter, M. Fiocco, R.B. Geskus, Tutorial in biostatistics: competing risks and multi-state models, Statistics in Medicine 26(11) (2007) 2389–2430. doi:10.1002/sim.2712.

11. M.T. Koller, H. Raatz, E.W. Steyerberg, M. Wolbers, Competing risks and the clinical community: irrelevance or ignorance?, Statistics in Medicine 31(11–12) (2012) 1089–1097. doi:10.1002/sim.4367.

12. G. Tutz, M. Schmid, Modeling Discrete Time-to-Event Data, Springer Series in Statistics (2016). doi:10.1007/978-3-319-28158-2. URLhttps://link.springer.com/book/10.1007/978-3-319-28158-2

13. G. Ke, Q. Meng, T. Finley, et al., LightGBM: a highly efficient gradient boosting decision tree, Advances in Neural Information Processing Systems 30 (2017) 3146–3154.

14. L. Grinsztajn, E. Oyallon, G. Varoquaux, Why do tree-based models still outperform deep learning on typical tabular data?, Advances in Neural Information Processing Systems 35 (2022) 507–520.

15. R. Shwartz-Ziv, A. Armon, Tabular data: deep learning is not all you need, Information Fusion 81 (2022) 84–90. doi:10.1016/j.inffus.2021.11.011.

16. D. Agniel, I.S. Kohane, G.M. Weber, Biases in electronic health record data due to processes within the healthcare system: retrospective observational study, BMJ 361 (2018) k1479. doi:10.1136/bmj.k1479.

17. J. Josse, J.M. Chen, N. Prost, G. Varoquaux, E. Scornet, On the consistency of supervised learning with missing values, Statistical Papers 65(9) (2024). doi:10.1007/s00362-024-01550-4

18. T. Gneiting, A.E. Raftery, Strictly proper scoring rules, prediction, and estimation, Journal of the American Statistical Association 102(477) (2007) 359–378. doi:10.1198/016214506000001437.

19. E.S. Epstein, A scoring system for probability forecasts of ranked categories, Journal of Applied Meteorology 8(6) (1969) 985–987. doi:10.1175/1520-0450(1969)008<0985:ASSFPF>2.0.CO;2.

20. A.H. Murphy, A note on the ranked probability score, Journal of Applied Meteorology 10(1) (1971) 155–156. doi:10.1175/1520-0450(1971)010<0155:ANOTRP>2.0.CO;2.

21. A. Subbaswamy, S. Saria, From development to deployment: dataset shift, causality, and shift-stable models in health AI, Biostatistics 21(2) (2020) 345–352. doi:10.1093/biostatistics/kxz041.

22. T.P.A. Debray, Y. Vergouwe, H. Koffijberg, D. Nieboer, E.W. Steyerberg, K.G.M. Moons, A new framework to enhance the interpretation of external validation studies of clinical prediction models, Journal of Clinical Epidemiology 68(3) (2015) 279–289. doi:10.1016/j.jclinepi.2014.06.018

23. R.D. Riley, J. Ensor, K.I.E. Snell, et al., External validation of clinical prediction models using big datasets from e-health records or IPD meta-analysis: opportunities and challenges, BMJ 353 (2016) i3140. doi:10.1136/bmj.i3140.

24. A.E.W. Johnson, L. Bulgarelli, L. Shen, et al., MIMIC-IV, a freely accessible electronic health record dataset, Scientific Data 10(1) (2023) 1. doi:10.1038/s41597-022-01899-x.

25. T.J. Pollard, A.E.W. Johnson, J.D. Raffa, et al., The eICU Collaborative Research Database, a freely available multi-center database for critical care research, Scientific Data 5 (2018) 180178. doi:10.1038/sdata.2018.178.

26. A.L. Goldberger, L.A.N. Amaral, L. Glass, et al., PhysioBank, PhysioToolkit, and PhysioNet, Circulation 101(23) (2000) e215–e220. doi:10.1161/01.cir.101.23.e215.

27. A.E.W. Johnson, D.J. Stone, L.A. Celi, T.J. Pollard, The MIMIC Code Repository: enabling reproducibility in critical care research, Journal of the American Medical Informatics Association 25(1) (2018) 32–39. doi:10.1093/jamia/ocx084.

28. B. Van Calster, D. Nieboer, Y. Vergouwe, et al., A calibration hierarchy for risk models was defined: from utopia to empirical data, Journal of Clinical Epidemiology 74 (2016) 167–176. doi:10.1016/j.jclinepi.2015.12.005.

29. P.C. Austin, E.W. Steyerberg, The Integrated Calibration Index (ICI) and related metrics for quantifying the calibration of logistic regression models, Statistics in Medicine 38(21) (2019) 4051–4065. doi:10.1002/sim.8281.

30. K. Stone, R. Zwiggelaar, P. Jones, N. Mac Parthaláin, A systematic review of the prediction of hospital length of stay: towards a unified framework, PLOS Digital Health 1(4) (2022) e0000017. doi:10.1371/journal.pdig.0000017.

31. S. Gokhale, D. Taylor, J. Gill, et al., Hospital length of stay prediction tools for all hospital admissions and general medicine populations: systematic review and meta-analysis, Frontiers in Medicine 10 (2023) 1192969. doi:10.3389/fmed.2023.1192969.

32. C. Zepeda-Lugo, A. Insfran-Rivarola, M. Sanchez-Lizarraga, et al., Evaluating artificial intelligence models for ICU length of stay prediction: a systematic review and meta-analysis, Healthcare 14(9) (2026) 1131. doi:10.3390/healthcare14091131.

33. L. Su, Z. Xu, F. Chang, et al., Early prediction of mortality, severity, and length of stay in the intensive care unit of sepsis patients based on Sepsis 3.0 by machine learning models, Frontiers in Medicine 8 (2021) 664966. doi:10.3389/fmed.2021.664966.

34. J.C. Espinosa-Moreno, F. García-García, N. Mas-Bilbao, et al., Modelling in-hospital length of stay: a comparison of linear and ensemble models for competing risk analysis, PLOS ONE 20(8) (2025) e0322101. doi:10.1371/journal.pone.0322101.

35. G.N. Brock, C. Barnes, J.A. Ramirez, J. Myers, How to handle mortality when investigating length of hospital stay and time to clinical stability, BMC Medical Research Methodology 11 (2011) 144. doi:10.1186/1471-2288-11-144.

36. N. van Geloven, D. Giardiello, E.F. Bonneville, et al., Validation of prediction models in the presence of competing risks: a guide through modern methods, BMJ 377 (2022) e069249. doi:10.1136/bmj-2021-069249.

37. G.S. Collins, P. Dhiman, J. Ma, et al., Evaluation of clinical prediction models (part 1): from development to external validation, BMJ 384 (2024) e074819. doi:10.1136/bmj-2023-074819.

38. R.D. Riley, L. Archer, K.I.E. Snell, et al., Evaluation of clinical prediction models (part 2): how to undertake an external validation study, BMJ 384 (2024) e074820. doi:10.1136/bmj-2023-074820.

39. P.C. Austin, D. van Klaveren, Y. Vergouwe, et al., Geographic and temporal validity of prediction models: different approaches were useful to examine model performance, Journal of Clinical Epidemiology 79 (2016) 76–85. doi:10.1016/j.jclinepi.2016.05.007.

40. B. Van Calster, D.J. McLernon, M. van Smeden, L. Wynants, E.W. Steyerberg, Calibration: the Achilles heel of predictive analytics, BMC Medicine 17 (2019) 230. doi:10.1186/s12916-019-1466-7.

