## Supplementary Material for "Predicting Hospital Length of Stay After ICU Admission for Sepsis: A Discrete-Time Competing-Risks Model"

### Supplementary tables

**Supplementary Table S1. Outcomes by cohort.**

| **Characteristic** | **MIMIC-IV, all stays** | **MIMIC-IV training** | **MIMIC-IV calibration** | **MIMIC-IV test** | **eICU-CRD** |
| --- | --- | --- | --- | --- | --- |
| ICU stays, n | 21,781 | 13,066 | 4,398 | 4,317 | 18,106 |
| Patients, n | 18,061 | 10,836 | 3,612 | 3,613 | 16,604 |
| Hospitals, n | 1 | 1 | 1 | 1 | 197 |
| Prolonged stay (still in hospital after day 14), n (%) | 4,165 (19.1) | 2,499 (19.1) | 835 (19.0) | 831 (19.2) | 2,676 (14.8) |
| Death by day 14, n (%) | 2,517 (11.6) | 1,524 (11.7) | 503 (11.4) | 490 (11.4) | 2,348 (13.0) |
| In-hospital death, n (%) | 3,074 (14.1) | 1,873 (14.3) | 616 (14.0) | 585 (13.6) | 2,704 (14.9) |
| Discharged alive by day 14, n (%) | 15,099 (69.3) | 9,043 (69.2) | 3,060 (69.6) | 2,996 (69.4) | 13,082 (72.3) |
| Left hospital (alive or dead) by day 3, % | 18.8 | 18.9 | 18.7 | 18.5 | 25.5 |
| Hospital length of stay, days, median [IQR] | 8.0 [5.0–14.0] | — | — | — | 7.2 [4.4–12.3] |

Day 1 begins at the prediction time, 24 hours after ICU admission; the horizon is 14 days after prediction. Prolonged stay: still in hospital after day 14 (event day 15). Death by day 14: in-hospital death on days 1–14. Discharged alive by day 14: discharge alive on days 1–14. Left hospital by day 3: discharge alive or death on days 1–3.

In-hospital death uses the hospital mortality flag and includes deaths after day 14.

**Supplementary Table S2. Model performance for prolonged stay, death by day 14 and the event-day distribution.**

| **Analysis** | **Stays, n (clusters)** | **Prolonged stay prevalence, %** | **Prolonged-stay AUROC (95% CI)** | **Lift (95% CI)** | **Death-by-day-14 AUROC (95% CI)** | **RPSS vs MIMIC-IV training (95% CI)** | **RPSS vs eICU-CRD (95% CI)** |
| --- | --- | --- | --- | --- | --- | --- | --- |
| Trained on MIMIC-IV, tested on the MIMIC-IV test set (internal) | 4,317 (3,613) | 19.2 | 0.756 (0.738–0.775) | 0.222 (0.193–0.254) | 0.848 (0.830–0.866) | 0.151 (0.135–0.167) | 0.161 (0.144–0.177) |
| Trained on MIMIC-IV, tested on eICU-CRD (external, no recalibration) | 18,106 (197) | 14.8 | 0.692 (0.675–0.706) | 0.119 (0.101–0.133) | 0.818 (0.808–0.828) | 0.079 (0.068–0.090) | 0.068 (0.055–0.081) |
| Trained on eICU-CRD, hospital-held-out cross-validation (diagnostic)* | 18,106 (197) | 14.8 | 0.727 (0.713–0.739) | 0.156 (0.141–0.171) | 0.841 (0.833–0.851) | — | — |

*Each eICU-CRD hospital was predicted by a model trained on eICU-CRD stays from other hospitals. This row is a diagnostic of the performance achievable within eICU-CRD; it is not the external validation, which is the second row.

**Supplementary Table S3. Calibration by day for leaving hospital (alive or dead).**

| **Day** | **MIMIC-IV test: O/E (95% CI)** | **MIMIC-IV test: slope (95% CI)** | **eICU-CRD external: O/E (95% CI)** | **eICU-CRD external: slope (95% CI)** |
| --- | --- | --- | --- | --- |
| 1 | 0.945 (0.819–1.073) | 0.957 (0.845–1.093) | 0.867 (0.799–0.936) | 0.851 (0.784–0.920) |
| 2 | 0.950 (0.871–1.027) | 1.023 (0.913–1.143) | 0.942 (0.882–1.001) | 0.724 (0.670–0.779) |
| 3 | 0.944 (0.888–1.003) | 1.074 (0.975–1.180) | 1.027 (0.975–1.076) | 0.686 (0.629–0.742) |
| 4 | 0.946 (0.906–0.990) | 1.019 (0.935–1.115) | 1.045 (1.003–1.086) | 0.719 (0.661–0.773) |
| 5 | 0.977 (0.944–1.012) | 0.932 (0.857–1.015) | 1.059 (1.023–1.095) | 0.743 (0.689–0.796) |
| 6 | 0.981 (0.954–1.010) | 0.935 (0.860–1.018) | 1.055 (1.024–1.086) | 0.747 (0.689–0.800) |
| 7 | 0.993 (0.970–1.018) | 0.912 (0.836–0.990) | 1.060 (1.035–1.086) | 0.743 (0.686–0.792) |
| 8 | 0.988 (0.968–1.010) | 0.948 (0.867–1.037) | 1.056 (1.034–1.081) | 0.745 (0.692–0.791) |
| 9 | 0.996 (0.976–1.017) | 0.946 (0.864–1.037) | 1.053 (1.034–1.073) | 0.755 (0.694–0.813) |
| 10 | 0.996 (0.978–1.014) | 0.973 (0.888–1.062) | 1.050 (1.033–1.069) | 0.771 (0.709–0.827) |
| 11 | 0.990 (0.972–1.007) | 1.017 (0.927–1.124) | 1.048 (1.032–1.065) | 0.794 (0.727–0.854) |
| 12 | 0.991 (0.974–1.007) | 1.023 (0.928–1.128) | 1.044 (1.030–1.060) | 0.808 (0.736–0.878) |
| 13 | 0.993 (0.978–1.008) | 1.032 (0.933–1.141) | 1.043 (1.029–1.058) | 0.827 (0.751–0.892) |
| 14 | 0.997 (0.983–1.010) | 1.038 (0.930–1.156) | 1.045 (1.032–1.058) | 0.832 (0.745–0.906) |

Calibration of the predicted cumulative probability of leaving hospital (discharge alive or death) by day d, d = 1–14. O/E: observed proportion who left by day, d divided by the mean predicted probability. Slope: coefficient of the logit of the predicted probability in a logistic regression with an intercept (ideal value 1).

MIMIC-IV test: trained on MIMIC-IV, tested on the MIMIC-IV test set. eICU-CRD external: trained on MIMIC-IV, tested on eICU-CRD without recalibration.

95% CIs: 1,000 cluster bootstrap replicates (seed 42); clusters are patients in MIMIC-IV and hospitals in eICU-CRD.

**Supplementary Table S4. Additional calibration measures on days 3, 7 and 14.**

| **Analysis** | **Day** | **Calibration-in-the-large (95% CI)** | **ICI (95% CI)** | **ECE (95% CI)** |
| --- | --- | --- | --- | --- |
| MIMIC-IV test (internal) | 3 | -0.082 (-0.167–0.004) | 0.011 (0.008–0.022) | 0.020 (0.016–0.032) |
| MIMIC-IV test (internal) | 7 | -0.019 (-0.083–0.050) | 0.013 (0.008–0.025) | 0.018 (0.016–0.036) |
| MIMIC-IV test (internal) | 14 | -0.018 (-0.101–0.062) | 0.014 (0.008–0.023) | 0.018 (0.014–0.031) |
| eICU-CRD (external, no recalibration) | 3 | 0.041 (-0.038–0.114) | 0.033 (0.026–0.042) | 0.032 (0.027–0.042) |
| eICU-CRD (external, no recalibration) | 7 | 0.161 (0.096–0.232) | 0.046 (0.037–0.058) | 0.046 (0.038–0.059) |
| eICU-CRD (external, no recalibration) | 14 | 0.290 (0.203–0.390) | 0.039 (0.030–0.049) | 0.040 (0.031–0.051) |

Outcome: left hospital (alive or dead) by day d. Calibration-in-the-large: intercept of a logistic regression with the logit of the predicted probability as an offset (ideal value 0; positive values mean more stays left than predicted). ICI (integrated calibration index): mean absolute difference between a LOWESS-smoothed observed proportion and the predicted probability. ECE (expected calibration error): stay-weighted mean absolute difference between observed and predicted proportions across 10 equal-size groups of predicted probability.

95% CIs: 1,000 cluster bootstrap replicates (seed 42); clusters are patients in MIMIC-IV and hospitals in eICU-CRD.

**Supplementary Table S5. Within hospital transportability of prolonged-stay discrimination in eICU-CRD.**

| **Model** | **Hospitals included, n (% of stays)** | **Random-effects AUROC (95% CI)** | **95% prediction interval** | **τ²** | **Stay-weighted mean hospital AUROC** | **Pooled AUROC, all stays** |
| --- | --- | --- | --- | --- | --- | --- |
| Trained on MIMIC-IV, transported to eICU-CRD (no recalibration) | 78 (80.4) | 0.679 (0.664–0.694) | 0.601–0.758 | 0.0015 | 0.679 | 0.692 |
| Trained on eICU-CRD, hospital-held-out cross-validation | 78 (80.4) | 0.722 (0.707–0.737) | 0.633–0.811 | 0.0019 | 0.714 | 0.727 |

Within-hospital discrimination for prolonged stay (still in hospital after day 14) across eICU-CRD hospitals. A hospital was included when it had at least 10 prolonged stays and 10 other stays (78 of 197 hospitals).

Hospital AUROC standard errors were derived from 95% percentile intervals of 1,000 patient-cluster bootstrap replicates within each hospital. Random-effects pooling used the DerSimonian–Laird estimator of between-hospital variance (τ², shown to 4 decimals); the 95% prediction interval uses a t distribution with k − 1 degrees of freedom and describes the expected AUROC in a new hospital.

Pooled AUROC, all stays: a single AUROC over all eICU-CRD stays, which mixes within- and between-hospital ranking.

**Supplementary Table S6. Recalibration of the MIMIC-IV-trained model on eICU-CRD hospital subsets.**

| **Calibration step** | **Stays, n (hospitals)** | **Prolonged-stay AUROC (95% CI)** | **RPSS vs fitting-half reference (95% CI)** | **Day-14 O/E (95% CI)** | **Day-14 slope (95% CI)** |
| --- | --- | --- | --- | --- | --- |
| **Fitted on hospital half A (98 hospitals), evaluated on hospital half B (99 hospitals)** | | | | | |
| None (MIMIC-IV calibrator) | 8,916 (99) | 0.687 (0.661–0.710) | 0.067 (0.048–0.082) | 1.033 (1.016–1.051) | 0.798 (0.661–0.930) |
| Level (i): intercept and day terms re-estimated | 8,916 (99) | 0.699 (0.678–0.720) | 0.073 (0.056–0.090) | 0.991 (0.974–1.008) | 0.757 (0.651–0.867) |
| Level (ii): calibrator refitted | 8,916 (99) | 0.699 (0.679–0.720) | 0.082 (0.070–0.094) | 0.984 (0.967–1.002) | 0.925 (0.806–1.042) |
| **Fitted on hospital half B (99 hospitals), evaluated on hospital half A (98 hospitals)** | | | | | |
| None (MIMIC-IV calibrator) | 9,190 (98) | 0.698 (0.677–0.717) | 0.071 (0.051–0.089) | 1.057 (1.040–1.074) | 0.879 (0.773–0.976) |
| Level (i): intercept and day terms re-estimated | 9,190 (98) | 0.711 (0.692–0.728) | 0.080 (0.062–0.096) | 1.033 (1.016–1.051) | 0.856 (0.770–0.943) |
| Level (ii): calibrator refitted | 9,190 (98) | 0.708 (0.689–0.725) | 0.089 (0.075–0.102) | 1.017 (0.999–1.035) | 1.060 (0.965–1.154) |

eICU-CRD hospitals were split 50/50 (seed 42), stratified by region and bed-size category. The MIMIC-IV-trained hazard model was kept unchanged; only its multinomial calibrator was updated on one half and evaluated on the other half.

Level I: the MIMIC-IV calibrator was kept as an offset and an intercept and day-spline terms were re-estimated on the fitting half. Level II: the day-spline multinomial calibrator was refitted on the fitting half.

RPSS vs fitting-half reference: the reference forecast is the event-day distribution of the fitting half. Day-14 O/E and slope refer to the cumulative probability of leaving hospital (alive or dead) by day 14.

95% CIs: 1,000 hospital-cluster bootstrap replicates (seed 42) on the evaluation half.

**Supplementary Table S7. Sensitivity analyses.**

| **Analysis** | **Stays, n** | **Prolonged-stay AUROC (95% CI)** | **Lift (95% CI)** | **Death-by-day-14 AUROC (95% CI)** | **RPSS vs MIMIC-IV training (95% CI)** | **RPSS vs eICU-CRD (95% CI)** |
| --- | --- | --- | --- | --- | --- | --- |
| **Tested on the MIMIC-IV test set (internal)** | | | | | | |
| Reported model (120 predictors), for comparison | 4,317 | 0.756 (0.738–0.775) | 0.222 (0.193–0.254) | 0.848 (0.830–0.866) | 0.151 (0.135–0.167) | 0.161 (0.144–0.177) |
| Sensitivity analysis: refit without fluid variables (117 predictors) | 4,317 | 0.750 (0.731–0.768) | 0.212 (0.185–0.241) | 0.839 (0.821–0.857) | 0.146 (0.131–0.162) | 0.157 (0.140–0.173) |
| Sensitivity analysis: refit without race (119 predictors) | 4,317 | 0.757 (0.740–0.776) | 0.221 (0.194–0.252) | 0.845 (0.827–0.864) | 0.151 (0.135–0.167) | 0.161 (0.145–0.177) |
| **Tested on eICU-CRD (external, no recalibration)** | | | | | | |
| Reported model (120 predictors), for comparison | 18,106 | 0.692 (0.675–0.706) | 0.119 (0.101–0.133) | 0.818 (0.808–0.828) | 0.079 (0.068–0.090) | 0.068 (0.055–0.081) |
| Sensitivity analysis: refit without fluid variables (117 predictors) | 18,106 | 0.690 (0.673–0.703) | 0.119 (0.102–0.132) | 0.818 (0.808–0.828) | 0.074 (0.061–0.085) | 0.063 (0.048–0.076) |
| Sensitivity analysis: refit without race (119 predictors) | 18,106 | 0.693 (0.676–0.707) | 0.116 (0.099–0.130) | 0.818 (0.808–0.829) | 0.082 (0.071–0.093) | 0.072 (0.059–0.084) |

Sensitivity analyses refit the model on the MIMIC-IV training set with the same hyperparameters and calibration steps. Fluid variables removed: urine output, recorded fluid intake and recorded fluid output. Race removed: White race indicator.

Prolonged stay, lift and RPSS are defined as in Supplementary Table S2.

95% CIs: 1,000 cluster bootstrap replicates (seed 42); clusters are patients in MIMIC-IV and hospitals in eICU-CRD.

**Supplementary Table S8. Model predictors.**

| **Model predictor** | **MIMIC-IV, median [IQR] or n (%)** | **MIMIC-IV, % missing** | **eICU-CRD, median [IQR] or n (%)** | **eICU-CRD, % missing** |
| --- | --- | --- | --- | --- |
| **Demographics and admission (6)** | | | | |
| Age (years) | 68 [56–79] | 0.0 | 67 [56–78] | 0.0 |
| Female sex | 9,353 (42.9) | 0.0 | 8,807 (48.6) | 0.0 |
| White race | 14,743 (78.7) | 13.9 | 13,803 (81.0) | 5.9 |
| Admission weight (kg) | 77.8 [65.1–93.3] | 2.4 | 77.1 [63.5–95.25] | 2.1 |
| Hour of ICU admission (0–23) | 14 [6–19] | 0.0 | 10 [4–19] | 0.0 |
| Pre-ICU hospital time (days) | 0.06458 [0.02708–0.1799] | 0.0 | 0.1562 [0.05764–0.3528] | 0.0 |
| **Vital signs and Glasgow Coma Scale (25)** | | | | |
| Heart rate, minimum (bpm) | 71 [62–82] | 0.0 | 74 [64–86] | 0.9 |
| Heart rate, mean (bpm) | 86.07 [75.64–97.89] | 0.0 | 90.92 [79.72–102.9] | 0.9 |
| Heart rate, maximum (bpm) | 104 [91–119] | 0.0 | 114 [100–130] | 0.9 |
| Systolic blood pressure, minimum (mmHg) | 88 [79–97] | 0.0 | 78 [66–90] | 1.0 |
| Systolic blood pressure, mean (mmHg) | 112.4 [104.1–123.7] | 0.0 | 109.6 [101.3–121] | 1.0 |
| Systolic blood pressure, maximum (mmHg) | 144 [130–159] | 0.1 | 148 [133–167] | 1.0 |
| Diastolic blood pressure, minimum (mmHg) | 44 [38–50.5] | 0.0 | 40 [32–48] | 1.0 |
| Diastolic blood pressure, mean (mmHg) | 60.38 [54.5–67.13] | 0.0 | 59.92 [53.92–66.75] | 1.0 |
| Diastolic blood pressure, maximum (mmHg) | 84.25 [74–98] | 0.1 | 92 [79–109] | 1.0 |
| Mean arterial pressure, minimum (mmHg) | 57 [50–63] | 0.0 | 52 [43–61] | 0.9 |
| Mean arterial pressure, mean (mmHg) | 74.68 [69.11–81.5] | 0.0 | 74 [68.12–81.76] | 0.9 |
| Mean arterial pressure, maximum (mmHg) | 100 [89–113] | 0.0 | 107 [94–126] | 0.9 |
| Respiratory rate, minimum (breaths/min) | 13 [10–15] | 0.0 | 12 [9–16] | 8.1 |
| Respiratory rate, mean (breaths/min) | 19.25 [16.85–22.22] | 0.0 | 20.78 [17.71–24.37] | 8.1 |
| Respiratory rate, maximum (breaths/min) | 28 [24–32] | 0.0 | 32 [27–38] | 9.0 |
| SpO₂, minimum (%) | 92 [90–95] | 0.0 | 88 [80–92] | 1.4 |
| SpO₂, mean (%) | 97.12 [95.71–98.45] | 0.0 | 96.96 [95.41–98.38] | 1.4 |
| SpO₂, maximum (%) | 100 [100–100] | 0.0 | 100 [100–100] | 1.4 |
| Temperature, minimum (°C) | 36.44 [36.1–36.67] | 2.7 | 36.39 [36–36.7] | 3.5 |
| Temperature, mean (°C) | 36.85 [36.59–37.18] | 2.7 | 36.91 [36.6–37.34] | 3.5 |
| Temperature, maximum (°C) | 37.3 [37–37.89] | 2.7 | 37.5 [37–38.33] | 3.5 |
| Glucose (vital signs), minimum (mg/dL) | 104 [87–127] | 0.5 | 107 [84–133] | 30.1 |
| Glucose (vital signs), mean (mg/dL) | 132 [111–165] | 0.6 | 137 [109–175.5] | 30.1 |
| Glucose (vital signs), maximum (mg/dL) | 164 [127–219] | 0.6 | 169 [129–235] | 30.1 |
| Glasgow Coma Scale, minimum | 14 [13–15] | 46.8 | 15 [13–15] | 48.4 |
| **Laboratory (47)** | | | | |
| Serum albumin, minimum (g/dL) | 3 [2.6–3.5] | 47.0 | 2.5 [2.1–3] | 20.2 |
| Serum albumin, maximum (g/dL) | 3.2 [2.7–3.6] | 47.0 | 2.8 [2.3–3.3] | 20.2 |
| Alkaline phosphatase, maximum (IU/L) | 93 [67–145] | 33.3 | 95 [69–139] | 22.6 |
| Alanine aminotransferase, maximum (IU/L) | 29 [17–66] | 33.2 | 28 [17–53] | 23.2 |
| Aspartate aminotransferase, minimum (IU/L) | 38 [23–80] | 32.8 | 30 [19–60] | 22.7 |
| Aspartate aminotransferase, maximum (IU/L) | 44 [26–106] | 32.8 | 35 [21–74] | 22.7 |
| Anion gap, minimum (mmol/L) | 13 [11–15] | 0.3 | 10 [7.3–13] | 20.8 |
| Anion gap, maximum (mmol/L) | 16 [14–20] | 0.3 | 13 [10–16] | 20.8 |
| Band neutrophils, minimum (%) | 2 [0–7] | 76.6 | 9 [3–18] | 78.6 |
| Band neutrophils, maximum (%) | 3 [0–10] | 76.6 | 12 [5–22] | 78.6 |
| Bicarbonate, minimum (mmol/L) | 21 [18–24] | 0.2 | 21 [18–25] | 9.1 |
| Bicarbonate, maximum (mmol/L) | 24 [21–27] | 0.2 | 24 [21–27] | 9.1 |
| Total bilirubin, maximum (mg/dL) | 0.7 [0.4–1.7] | 33.3 | 0.7 [0.5–1.3] | 24.5 |
| Blood urea nitrogen, maximum (mg/dL) | 26 [17–43] | 0.1 | 29 [18–48] | 1.6 |
| Total calcium, minimum (mg/dL) | 8 [7.5–8.5] | 4.8 | 7.9 [7.3–8.4] | 3.2 |
| Total calcium, maximum (mg/dL) | 8.5 [8–9] | 4.8 | 8.4 [7.8–9] | 3.2 |
| Serum chloride, minimum (mmol/L) | 102 [97–106] | 0.2 | 102 [98–107] | 2.0 |
| Serum chloride, maximum (mmol/L) | 106 [102–110] | 0.2 | 106 [102–111] | 2.0 |
| Creatine kinase, minimum (IU/L) | 117 [52–325] | 61.7 | 114 [50–342] | 72.0 |
| Creatine kinase, maximum (IU/L) | 148 [63–467] | 61.7 | 134 [57–443] | 72.0 |
| CK-MB, maximum (ng/mL) | 5 [3–12] | 64.7 | 4.3 [1.99–9.9] | 84.6 |
| Creatinine, minimum (mg/dL) | 1 [0.7–1.6] | 0.1 | 1.2 [0.8–2.013] | 1.6 |
| Creatinine, maximum (mg/dL) | 1.2 [0.9–2.1] | 0.1 | 1.45 [0.92–2.5] | 1.6 |
| Fibrinogen, minimum (mg/dL) | 244 [171–384] | 70.5 | 407 [263.5–556] | 93.5 |
| Fibrinogen, maximum (mg/dL) | 267 [194–411] | 70.5 | 419 [280–573] | 93.5 |
| Glucose (laboratory), minimum (mg/dL) | 110 [92–134] | 0.4 | 113 [93–143] | 2.1 |
| Glucose (laboratory), maximum (mg/dL) | 148 [119–202] | 0.4 | 148 [116–203] | 2.1 |
| Hematocrit, minimum (%) | 29.2 [25–33.8] | 0.2 | 30.8 [26.5–35.2] | 2.1 |
| Hematocrit, maximum (%) | 33.7 [29.6–38.4] | 0.2 | 34 [29.5–39] | 2.1 |
| INR, minimum | 1.2 [1.1–1.5] | 6.7 | 1.3 [1.1–1.6] | 41.0 |
| INR, maximum | 1.4 [1.2–1.7] | 6.7 | 1.32 [1.16–1.8] | 41.0 |
| Platelet count, minimum (×10⁹/L) | 165 [111–234] | 0.2 | 178 [122–248] | 3.1 |
| Platelet count, maximum (×10⁹/L) | 206 [145–283] | 0.2 | 207 [143–288] | 3.1 |
| Potassium, minimum (mmol/L) | 3.9 [3.5–4.3] | 0.2 | 3.8 [3.4–4.2] | 1.8 |
| Potassium, maximum (mmol/L) | 4.5 [4.1–5] | 0.2 | 4.3 [3.9–4.8] | 1.8 |
| Partial thromboplastin time, minimum (s) | 29.5 [26.2–34.2] | 7.1 | 33 [28.5–38.9] | 58.7 |
| Partial thromboplastin time, maximum (s) | 33.3 [28.6–43.9] | 7.1 | 34 [29.3–42] | 58.7 |
| Sodium, minimum (mmol/L) | 137 [134–140] | 0.2 | 137 [133–140] | 1.5 |
| Sodium, maximum (mmol/L) | 140 [137–143] | 0.2 | 139 [136–142] | 1.5 |
| White blood cell count, minimum (×10⁹/L) | 9.6 [6.6–13.5] | 0.2 | 11.9 [7.85–17.1] | 2.3 |
| White blood cell count, maximum (×10⁹/L) | 13.4 [9.3–18.6] | 0.2 | 15.1 [10.2–21.4] | 2.3 |
| LDH, maximum (IU/L) | 286 [209–453] | 60.2 | 295 [203–527.2] | 95.0 |
| Lipase, maximum (IU/L) | 31 [18–58] | 71.2 | 55 [21–132] | 82.4 |
| Magnesium, minimum (mg/dL) | 1.8 [1.6–2.1] | 2.6 | 1.8 [1.5–2] | 33.9 |
| Magnesium, maximum (mg/dL) | 2.1 [1.9–2.4] | 2.6 | 2 [1.7–2.2] | 33.9 |
| Phosphate, minimum (mg/dL) | 3.2 [2.5–4] | 4.9 | 3.2 [2.4–4.2] | 53.8 |
| Phosphate, maximum (mg/dL) | 3.8 [3.2–4.8] | 4.9 | 3.6 [2.8–4.7] | 53.8 |
| **Blood gas (18)** | | | | |
| Base excess, minimum (mmol/L) | -3 [-6–0] | 24.3 | -4.5 [-9.2–0] | 45.9 |
| Base excess, maximum (mmol/L) | 0 [-2–3] | 24.3 | -2.3 [-6–1.1] | 45.9 |
| Ionized calcium, minimum (mmol/L) | 1.07 [1–1.12] | 55.7 | 1.1 [1.023–1.17] | 81.1 |
| Ionized calcium, maximum (mmol/L) | 1.16 [1.09–1.23] | 55.7 | 1.13 [1.068–1.198] | 81.1 |
| Blood-gas lactate, minimum (mmol/L) | 1.4 [1–2] | 32.0 | 1.5 [1–2.3] | 24.1 |
| Blood-gas lactate, maximum (mmol/L) | 2.2 [1.4–3.5] | 32.1 | 2.4 [1.4–4.1] | 24.2 |
| Blood-gas PCO₂, minimum (mmHg) | 36 [31–42] | 24.3 | 34.6 [29–41.3] | 46.2 |
| Blood-gas PCO₂, maximum (mmHg) | 46 [40–54] | 24.3 | 40.05 [33–50.17] | 46.2 |
| Blood-gas pH, minimum | 7.32 [7.25–7.38] | 24.3 | 7.33 [7.233–7.4] | 45.3 |
| Blood-gas pH, maximum | 7.41 [7.36–7.46] | 24.3 | 7.39 [7.334–7.442] | 45.3 |
| Blood-gas PO₂, minimum (mmHg) | 62 [40–95] | 24.3 | 76 [61–99] | 45.4 |
| Blood-gas PO₂, maximum (mmHg) | 147 [79–295.2] | 24.3 | 112 [80–181] | 45.4 |
| Blood-gas oxygen saturation, minimum (%) | 92 [72–97] | 61.3 | 94.6 [90–97] | 52.9 |
| Blood-gas oxygen saturation, maximum (%) | 97 [86–98] | 61.3 | 97.8 [95–99] | 52.9 |
| Blood-gas temperature, minimum (°C) | 36.7 [36.3–37.2] | 69.0 | 37 [36.9–37] | 79.1 |
| Blood-gas temperature, maximum (°C) | 37.1 [36.7–37.7] | 69.0 | 37 [37–37.1] | 79.1 |
| Blood-gas total CO₂, minimum (mmol/L) | 23 [19–26] | 24.3 | 22 [17.9–26] | 77.2 |
| Blood-gas total CO₂, maximum (mmol/L) | 26 [23–29] | 24.3 | 24 [20.6–29] | 77.2 |
| **Treatments and organ support (21)** | | | | |
| Norepinephrine use | 6,091 (28.0) | 0.0 | 5,915 (32.7) | 0.0 |
| Epinephrine use | 841 (3.9) | 0.0 | 319 (1.8) | 0.0 |
| Dopamine use | 641 (2.9) | 0.0 | 629 (3.5) | 0.0 |
| Phenylephrine use | 3,747 (17.2) | 0.0 | 999 (5.5) | 0.0 |
| Vasopressin use | 1,410 (6.5) | 0.0 | 1,288 (7.1) | 0.0 |
| Invasive mechanical ventilation | 9,967 (45.8) | 0.0 | 5,842 (32.3) | 0.0 |
| Noninvasive ventilation | 466 (2.1) | 0.0 | 2,452 (13.5) | 0.0 |
| Supplemental oxygen use | 11,110 (51.0) | 0.0 | 4,216 (23.3) | 0.0 |
| Dialysis | 1,438 (6.6) | 0.0 | 991 (5.5) | 0.0 |
| Continuous renal replacement therapy | 315 (1.4) | 0.0 | 161 (0.9) | 0.0 |
| Dialysis catheter placement | 992 (4.6) | 0.0 | 130 (0.7) | 0.0 |
| Any blood product transfusion | 4,706 (21.6) | 0.0 | 1,062 (5.9) | 0.0 |
| Enteral nutrition | 1,208 (5.5) | 0.0 | 1,569 (8.7) | 0.0 |
| Parenteral nutrition | 137 (0.6) | 0.0 | 47 (0.3) | 0.0 |
| Bronchoscopy | 641 (2.9) | 0.0 | 186 (1.0) | 0.0 |
| Cardiac arrest (procedure record) | 55 (0.3) | 0.0 | 0 (0.0) | 0.0 |
| Cardioversion | 72 (0.3) | 0.0 | 39 (0.2) | 0.0 |
| Chest tube placement | 109 (0.5) | 0.0 | 42 (0.2) | 0.0 |
| Intra-aortic balloon pump | 271 (1.2) | 0.0 | 8 (0.0) | 0.0 |
| Lumbar puncture | 197 (0.9) | 0.0 | 109 (0.6) | 0.0 |
| Paracentesis or thoracentesis | 210 (1.0) | 0.0 | 117 (0.6) | 0.0 |
| **Fluids (3)** | | | | |
| Recorded fluid intake (mL) | 4259 [2196–7168] | 0.0 | 2910 [1460–4649] | 39.9 |
| Recorded fluid output (mL) | 1910 [1055–3080] | 0.0 | 1250 [580–2245] | 23.1 |
| Urine output (mL) | 1480 [873–2310] | 3.8 | 1200 [551–2119] | 27.6 |

The model uses 120 predictors plus the day index (days 1–14) of the discrete-time hazard. Predictors summarize the first 24 hours after ICU admission. MIMIC-IV: all 21,781 stays; eICU-CRD: all 18,106 stays.

Continuous predictors: median [interquartile range] among non-missing values, shown to 4 significant digits. Binary predictors: n (%) with the characteristic among non-missing values. % missing: percentage of stays with no recorded value.

Laboratory units follow MIMIC-IV conventions (mmol/L for electrolytes, mg/dL for creatinine, urea nitrogen, glucose, calcium, magnesium and phosphate). Glucose (vital signs) is glucose recorded in the vital-sign data. Glasgow Coma Scale is set to missing when invasive ventilation is recorded.

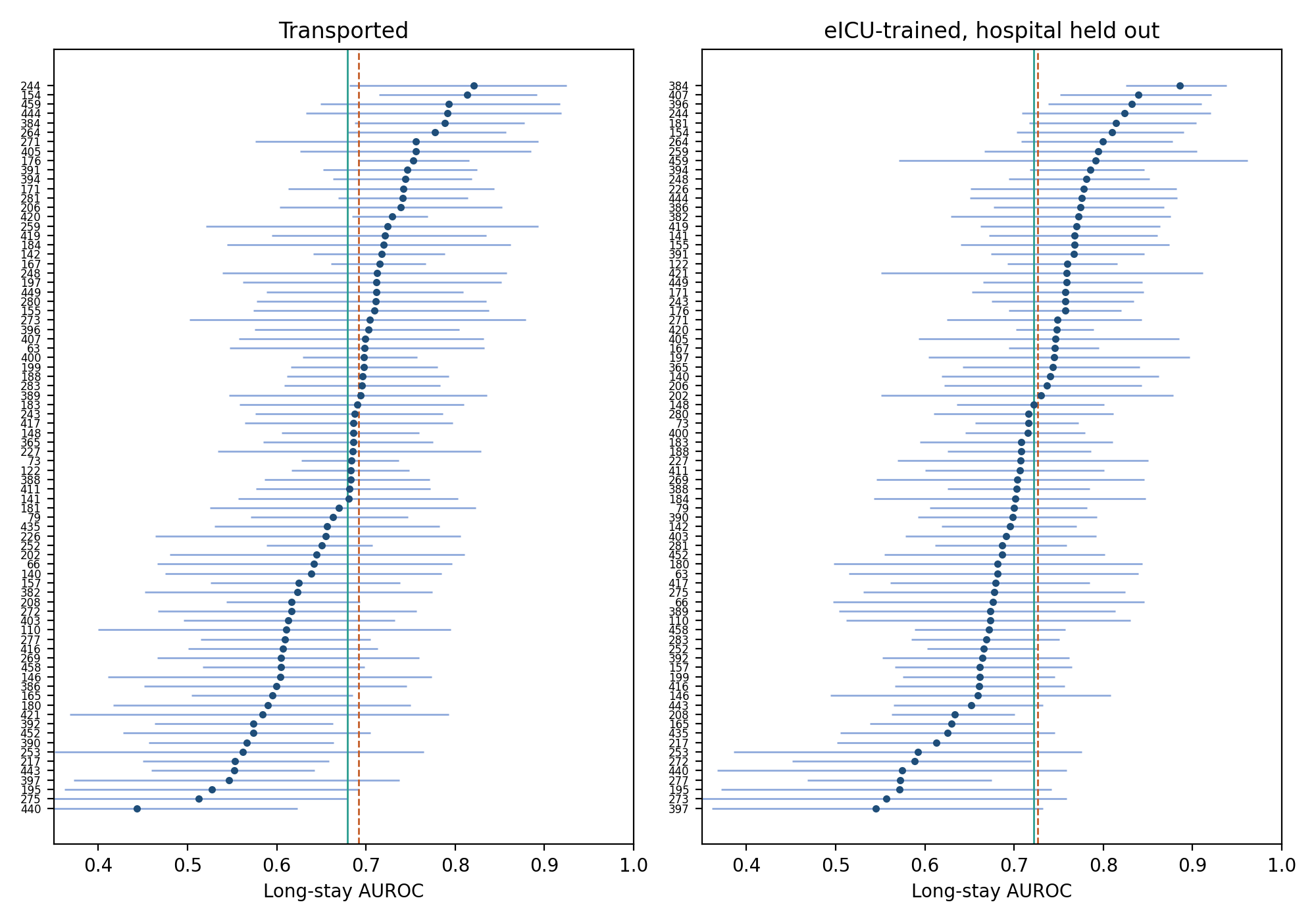

Figure 1 Hospital-level discrimination for prolonged hospital stay in eICU-CRD. The forest plots show the AUROC for predicting hospitalization beyond day 14 for the MIMIC-IV-trained model transported to eICU-CRD (left) and the model trained directly on eICU-CRD using hospital-held-out cross-validation (right). Each point represents an individual hospital, with horizontal lines indicating 95% confidence intervals. The solid green vertical line represents the random-effects mean AUROC across hospitals, while the dashed orange line represents the pooled AUROC across all patients. The analysis included 78 hospitals with at least 10 prolonged and 10 non-prolonged stays.

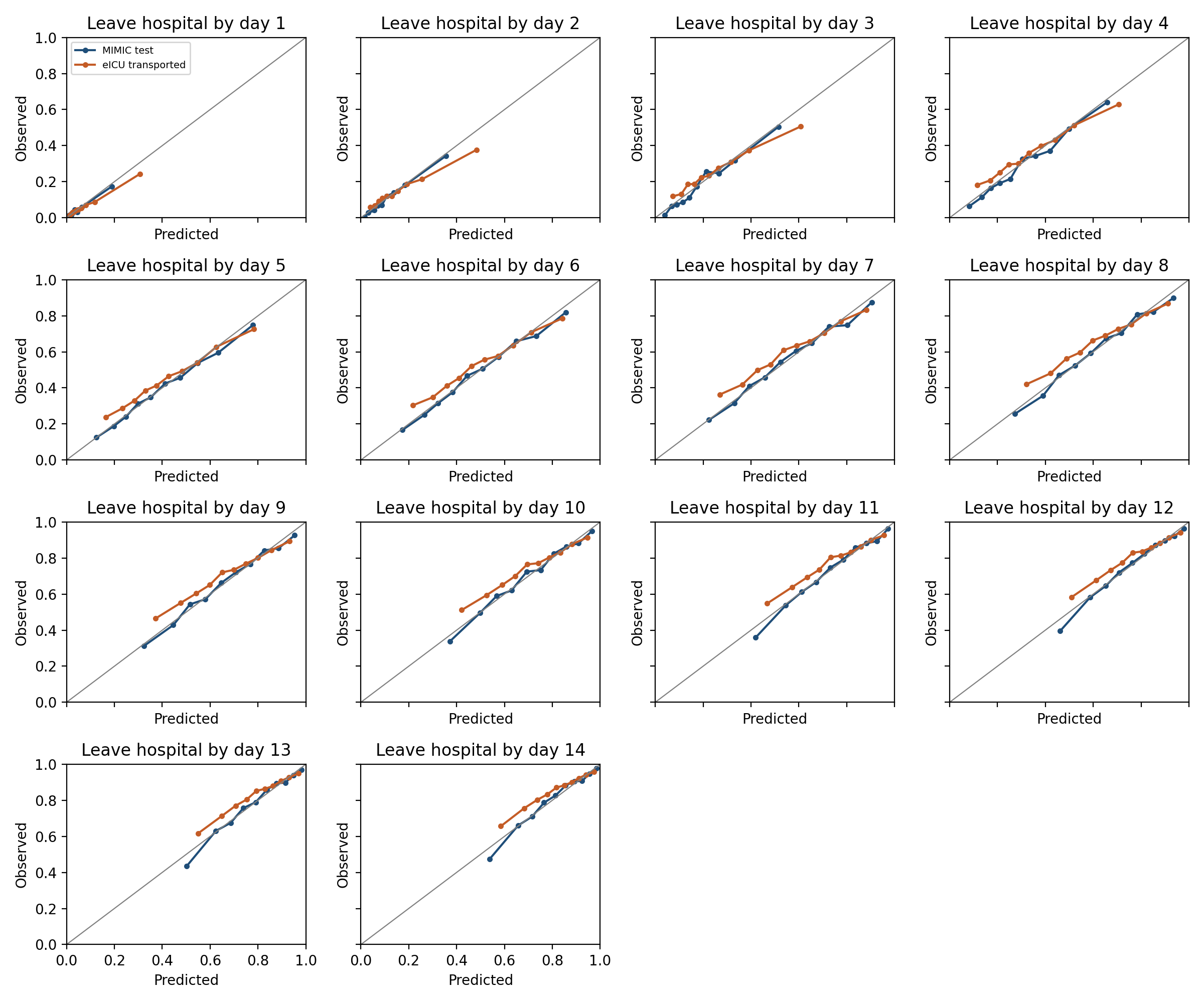

Figure 2 Calibration of predicted hospital departure by day 1 through day 14. Predicted and observed cumulative probabilities of leaving hospital, either through discharge alive or in-hospital death, are shown for the MIMIC-IV held-out test set (blue) and the eICU-CRD external validation cohort (orange). Each point represents a group of patients based on deciles of predicted probability. The grey diagonal line indicates perfect calibration, where predicted and observed probabilities are equal. Values above the diagonal indicate underprediction of hospital departure, while values below indicate overprediction.

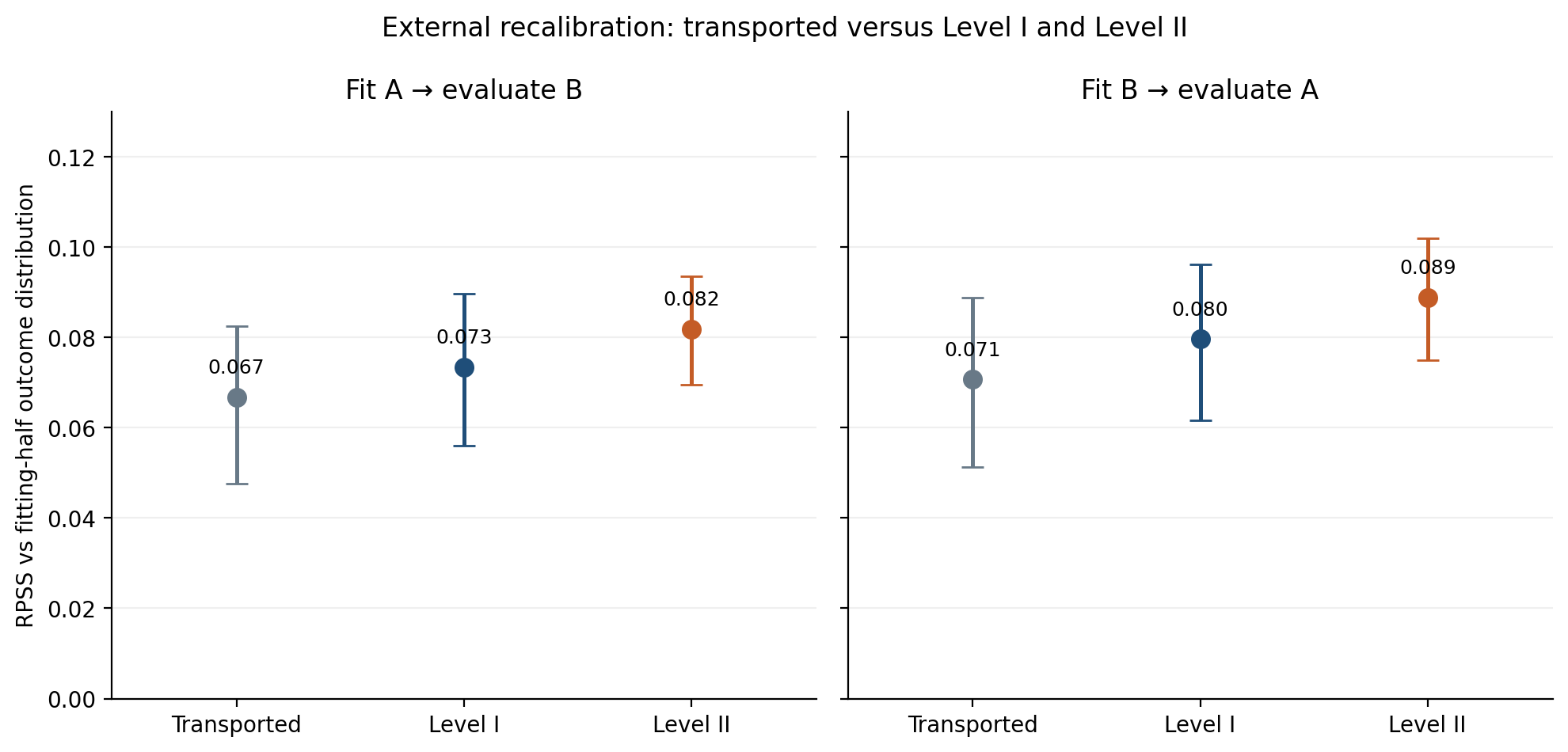

Figure 3 Effect of local recalibration on hospital-departure prediction in eICU-CRD. The ranked probability skill score (RPSS) is shown for the transported model without local recalibration, Level I recalibration (updating intercepts and day-dependent terms), and Level II recalibration (refitting the multinomial calibrator). Recalibration was fitted using hospitals in group A and evaluated in group B (left), then repeated in the opposite direction (right). RPSS was calculated relative to the observed hospital-departure distribution in the respective fitting half. Points represent RPSS estimates, and vertical bars indicate 95% confidence intervals. Higher RPSS values indicate better prediction of hospital-departure times relative to the reference distribution.

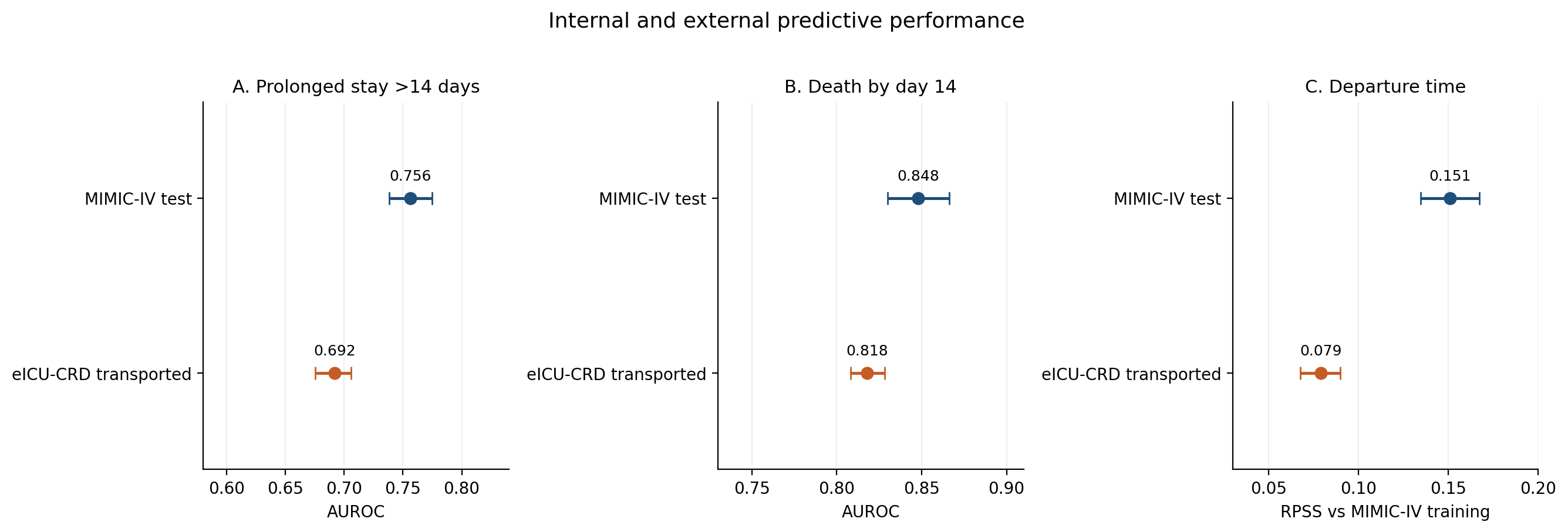
Figure 4 Internal and external predictive performance of the hospital-departure model. Model performance is compared between the MIMIC-IV held-out test set (blue) and the eICU-CRD external validation cohort without refitting (orange). Panel A shows the area under the receiver operating characteristic curve (AUROC) for predicting prolonged hospitalization beyond day 14. Panel B shows the AUROC for predicting in-hospital death by day 14. Panel C shows the ranked probability skill score (RPSS) for the predicted distribution of hospital-departure times, relative to the observed departure-time distribution in the MIMIC-IV training set. Points represent performance estimates, and horizontal bars indicate 95% confidence intervals. Higher values indicate better predictive performance.

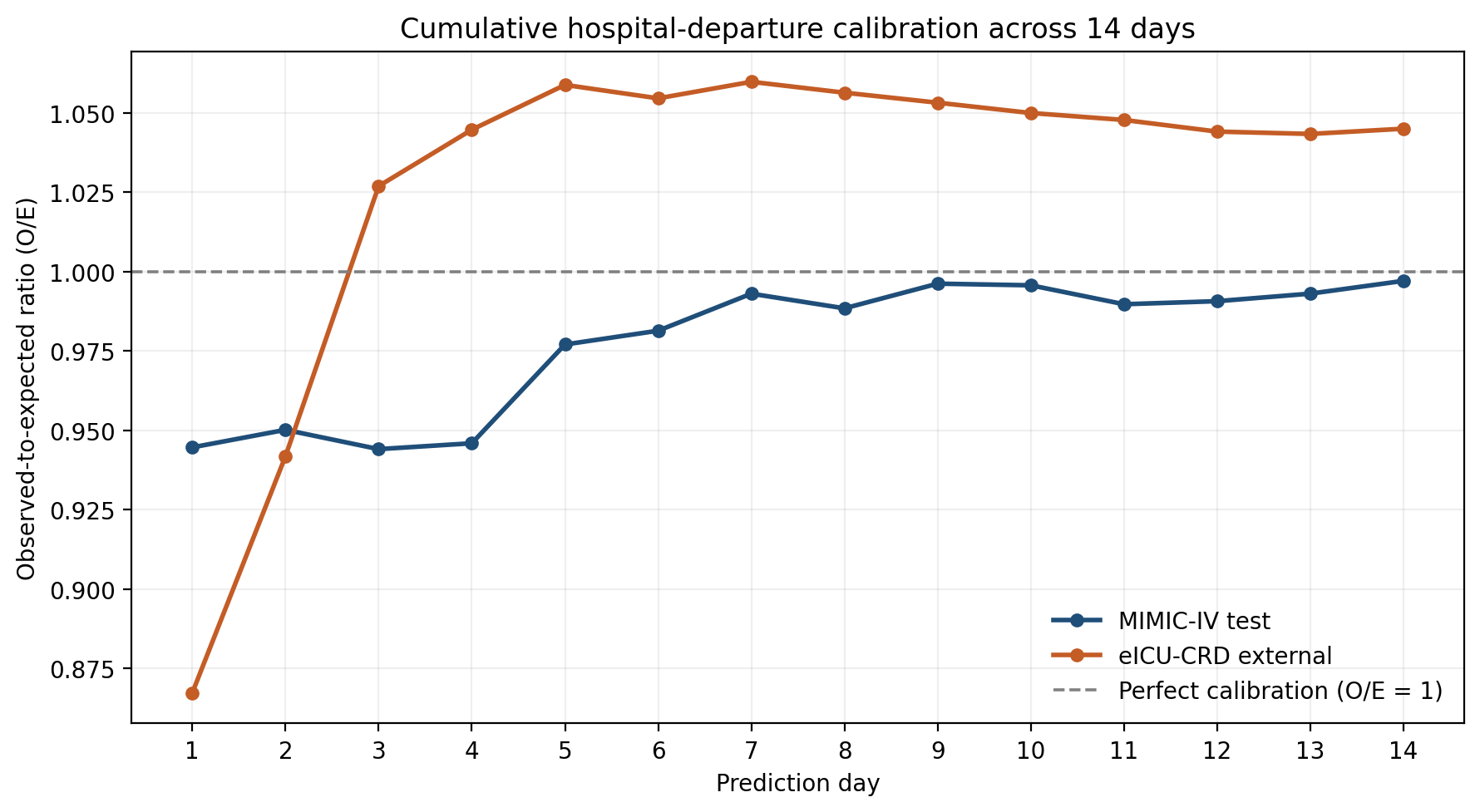
Figure 5 Calibration of cumulative hospital-departure probabilities across the 14-day prediction horizon. Observed-to-expected (O/E) ratios for the cumulative probability of leaving hospital, either through discharge alive or in-hospital death, are shown for the MIMIC-IV held-out test set (blue) and the eICU-CRD external validation (orange). Each point represents the O/E ratio for departures occurring by the end of the corresponding prediction day. The dashed horizontal line indicates perfect calibration (O/E = 1). Values above one indicate underprediction of cumulative hospital departures, while values below one indicate overprediction. The figure shows generally close agreement between observed and expected departures in MIMIC-IV, with greater time-dependent variation in eICU-CRD.
